# Biallelic *BORCS7* variants define a novel BORC-associated neurological disorder linked to impaired lysosome dynamics

**DOI:** 10.64898/2026.12.01.26369150

**Authors:** Raffaella De Pace, Reza Maroofian, Adeline Paimboeuf, Maha Zaki, Mariasavina Severino, Adriana E. Golding, Chad D. Williamson, Florencia Del Viso, Isabelle Thiffault, Emily G. Farrow, Andrés Server Alonso, Sofia L. Skaatun, Knut-Eirik Heltne, Kristian Tveten, Charlotte von der Lippe, Anne Sauvé, Fuad Al Mutairi, Fatemeh Eghbal, Narges Hashemi, Shima Imannezhad, Mahya Hosseini, Ehsan Ghayoor Karimiani, Payam Sarraf, Fatima Rahman, Shazia Maqbool, Mohamed S. Abdel-Hamid, Mahmoud Y. Issa, Ali Kadhim Al-Husseinawi, Lucas Otaño, Laura Igarzábal, Marta Hervás García, Vasiliki Karageorgou, Giovanni Zifarelli, Agostina Tardivo, Peter Bauer, Aida Bertoli-Avella, Henry Houlden, Shunmoogum Patten, Juan S. Bonifacino

**Author notes:** These authors contributed equally to this work (Raffaella De Pace, Reza Maroofian, Adeline Paimboeuf).

## Abstract

The hetero-octameric BLOC-1-related complex (BORC) regulates lysosomal vesicle dynamics by recruiting ARL8 and its effectors, thereby supporting neuronal homeostasis. Although biallelic variants in other BORC subunits have been shown to cause severe neurodevelopmental disorders, the involvement of BORC-subunit 7 (BORCS7) in human disease remains uncharacterized.

Through exome or genome sequencing, we identified 11 individuals from 10 unrelated families affected by a neurodevelopmental disorder who harbored homozygous or compound heterozygous *BORCS7* variants. We characterized their clinical, neuroimaging, and genetic features, and investigated disease mechanisms using a heterologous expression system in human cell lines, patient-derived fibroblasts, and a zebrafish knockout model.

Nine distinct *BORCS7* variants (missense, nonsense, splice-site, start-loss, and gross deletion) were identified in these individuals. The clinical spectrum spanned a phenotypic continuum, ranging from prenatal/neonatal lethality with severe congenital brain malformations to childhood-onset developmental encephalopathy characterized by global developmental delay, intellectual disability, epilepsy, spasticity, feeding difficulties, and delayed myelination with corpus callosum abnormalities.

Functional analyses of selected variants in a heterologous expression system revealed they reduce BORCS7 protein or *BORCS7* transcript levels, or impair BORCS7 assembly into BORC. Consequently, peripheral lysosomal vesicle distribution and autophagy are disrupted. Analysis of fibroblasts from one patient recapitulate these lysosomal-vesicle and autophagic defects, additionally showing impaired cell spreading. In vivo, *borcs7*-knockout zebrafish exhibit microcephaly, increased neuronal apoptosis, abnormal lysosomal vesicle organization, impaired motor axon growth, reduced myotome size, and locomotor deficits, recapitulating key aspects of the human phenotype and providing additional insight into disease pathogenesis.

Our findings thus establish *BORCS7* variants as a cause for a novel form of autosomal recessive developmental encephalopathy, with clinical severity correlating with loss of BORC activity. Convergent genetic, cellular, and in vivo evidence demonstrates that impaired BORC assembly and/or function disrupts lysosomal vesicle dynamics, brain development, and neuronal survival. Together with disorders linked to pathogenic variants in other BORC subunits, these results establish defective BORC-dependent lysosomal vesicle dynamics and function as a unifying mechanism underlying this emerging class of neurodevelopmental disorders.

**Non-specialist summary:** De Pace et al. identify *BORCS7* variants as a new cause of severe neurodevelopmental disease and show that loss of BORCS7 disrupts lysosome movement and function. Their findings reveal an essential role for lysosome dynamics in brain development and neuronal health.

## Introduction

Lysosomes are hubs of cellular homeostasis, integrating degradative, metabolic, and signaling functions essential for cell survival and differentiation.^1,2^ In the nervous system, these functions have particular importance due to the extreme polarization of neurons, the long distances over which cargos must be transported, and the limited regenerative capacity of neural tissue. Consequently, disruption of lysosomal function is increasingly recognized as a major pathogenic mechanism underlying a broad spectrum of neurodevelopmental and neurodegenerative disorders.^3,4^ Classical lysosomal diseases often present with severe early-onset neurological involvement, while more subtle defects in lysosomal functions have been implicated in late-onset neurodegeneration, including Parkinson’s disease, frontotemporal dementia, amyotrophic lateral sclerosis, and others. These observations underscore the critical contribution of lysosomal function to brain development, maintenance, and physiology.

An emerging theme in lysosome-related neurological disease is the importance of lysosome dynamics. Lysosomes are highly dynamic organelles whose spatial distribution within the cytoplasm influences their ability to interact and fuse with other organelles, to degrade and recycle substrates, and to engage in metabolic signaling throughout the cell.^5,6^ In neurons, transport of lysosomal vesicles is especially important for maintaining axonal integrity, synaptic function, and local proteostasis. Consequently, the molecular machinery that couples lysosomal vesicles to motor proteins has become a major focus of investigation in neuroscience.

A key regulator of lysosomal motility and positioning is the BLOC-one-related complex (BORC), a ubiquitously expressed hetero-octameric protein complex composed of BORCS1-8 subunits.^7,8^ BORC shares three of these subunits with the BLOC-1 complex: BLOC1S1 (also known as BORCS1, BLOS1 and GCN5L1), BLOC1S2 (also known as BORCS2, BLOS2) and SNAPIN (also known as BORCS3, BLOC1S7). While BLOC-1 associates with early endosomes to mediate the biogenesis of lysosome-related organelles (LROs) such as melanosomes and platelet dense bodies, BORC associates with the cytosolic surface of lysosomes and related vesicles, and promotes recruitment of the small GTPase ARL8 (ADP-ribosylation factor like 8). In turn, ARL8 engages kinesin-1 and kinesin-3 motors, enabling microtubule-dependent anterograde transport of lysosomal vesicles toward the cell periphery in non-polarized cells and into the axon in neurons.^7,9,10,11^ In addition to their roles in lysosomal motility, BORC and ARL8 have been implicated in the fusion of lysosomes with TGN-derived carrier vesicles, endosomes, phagosomes, and autophagosomes through interactions with the HOPS (homotypic fusion and vacuole protein sorting) complex.^12,13,14,15,16,17,18^

Studies in animal models have highlighted the nervous system’s particular vulnerability to BORC dysfunction. Genetic ablation of *Borcs5*^11^ or *Borcs7*^19^ in mice results in perinatal lethality associated with respiratory failure and feeding difficulties, while mice carrying a hypomorphic mutation in *Borcs7* develop progressive axonal dystrophy and motor impairment.^19^ At the cellular level, neurons lacking BORC subunits exhibit clustering of lysosomal vesicles within the soma and their depletion from axons, accompanied by axonal swellings, degenerative spheroids, autophagosome accumulation, and mitochondrial dysfunction.^11,20,21,22,23^ Despite the ubiquitous expression of BORC, these studies demonstrate that its loss predominantly manifests as nervous system pathology, emphasizing its critical role in the maintenance of neuronal health.

Consistent with these findings, in recent years, human genetic studies have begun to establish BORC as a disease-relevant complex. Biallelic pathogenic variants in several BORC subunits, including BORCS5,^24,22^ BORCS8,^21,25^ and the shared BORC/BLOC-1 subunits BLOC1S1^23^ and SNAPIN,^26^ have been associated with severe neurodevelopmental or early-infantile neurodegenerative disorders. Affected individuals typically present with early-onset global developmental delay, hypotonia progressing to spasticity, seizures, optic atrophy, and characteristic neuroimaging features such as hypomyelinating leukodystrophy, cerebral atrophy, and a thin corpus callosum. Functional studies of BORC-subunit variants have demonstrated reduced subunit expression and/or assembly, defective lysosomal distribution and function, and autophagy, linking the molecular role of BORC in lysosomal trafficking to human neurological disease.

While mouse studies have implicated Borcs7 in axonal maintenance and motor function, the involvement of BORCS7 (also known as diaskedin or C10orf32) in human disease remains to be characterized. To date, no systematic description of individuals with *BORCS7* variants has been reported, leaving a gap in our understanding of the phenotypic spectrum of BORC-related neurodevelopmental disease. Here, we report 11 affected individuals from 10 different families presenting with a severe neurodevelopmental disorder associated with homozygous or compound heterozygous variants in *BORCS7*. Exome or genome sequencing identified nine distinct missense, nonsense, splice-site, start-loss and gross deletion *BORCS7* variants in these individuals. Each variant was inherited from heterozygous, unaffected parents, consistent with autosomal recessive inheritance. Cellular studies of selected *BORCS7* variants revealed that they are defective in their ability to promote peripheral lysosome positioning, autophagic flux, and cell spreading. Furthermore, *in vivo* studies using zebrafish demonstrated the critical requirement of *borcs7* for the development of the vertebrate nervous system, consistent with the neurological presentation of BORCS7 deficiency in the human patients. Together, these findings identify *BORCS7* as a critical gene for human neurodevelopment and further support that disruption of BORC-mediated lysosomal vesicle dynamics leads to a distinctive and severe neurodevelopmental disorder.

## Material and methods

### Subject ascertainment and clinical and genetic studies

The study includes 11 affected individuals from 10 unrelated families. Approval for the study was granted by the institutional ethics committees of Children’s Mercy Kansas City Hospital (IRB# 11120514), the University College London (IRB# 310045/1571740/37/598), the King Abdullah International Medical Research Center (IRB# NRR24/116/12), and the Medical Research Ethics Committee of Egypt’s National Research Centre (NRC-MREC) for biomedical and clinical research involving human participants (IRB# 02410224). Written informed consent was obtained in accordance with the Declaration of Helsinki. Deidentified skin fibroblasts from FIV:1 and their parent were provided to the National Institutes of Health (NIH) laboratory for functional characterization. Skin fibroblasts from a deidentified healthy individual served as a control. Comprehensive clinical features, available brain MRI scans, family histories, and clinical notes were collected from all affected individuals and reviewed by a team of clinical geneticists and pediatric neurologists. Pediatric neuroradiologists evaluated the brain MRIs. Genome, exome, and Sanger sequencing were conducted at several research and clinical laboratories as previously described.^27,28,29^

### *In silico* characterization of *BORCS7* variants

To compare amino acid sequence identity of human BORCS7 to orthologs from other vertebrates, ortholog sequences were aligned using the NBCI Constraint-based Multiple Alignment Tool (COBALT; https://www.ncbi.nlm.nih.gov/tools/cobalt/cobalt.cgi?CMD=Web).^30^ For each residue of human BORCS7, the corresponding residue (if any) in each orthologous protein was found from the COBALT alignment and given a value of 1 if it exactly matched the human sequence, or 0 if it did not match or was absent. Total scores for each residue were determined and plotted using a color scale to differentiate regions of variable sequence identity.

BORC (composed of BLOC1S1 [NP_001478.2], BLOC1S2 [NP_776170.2], SNAPIN [NP_036569.1], KXD1 [NP_001165419.1], BORCS5 [NP_477517.1], BORCS6 [NP_060092.2], BORCS7 [NP_653192.2], and BORCS8 [NP_001139256.1]) was modeled using the AlphaFold2 version 2.3.2 build on the NIH High Performance Computing (HPC) Biowulf cluster (http://hpc.nih.gov/apps/alphafold2.html), with a database max template date set to 2024-01-20. The highest ranked model was analyzed in ChimeraX software (https://www.cgl.ucsf.edu/chimerax/) (Fig. 1D). Splicing defects were analyzed using Genomnis software (https://hsf.genomnis.com), Mobi software (https://mobidetails.chu-montpellier.fr), and SpliceAILookup software (https://spliceailookup.broadinstitute.org/).

**Figure 1.**
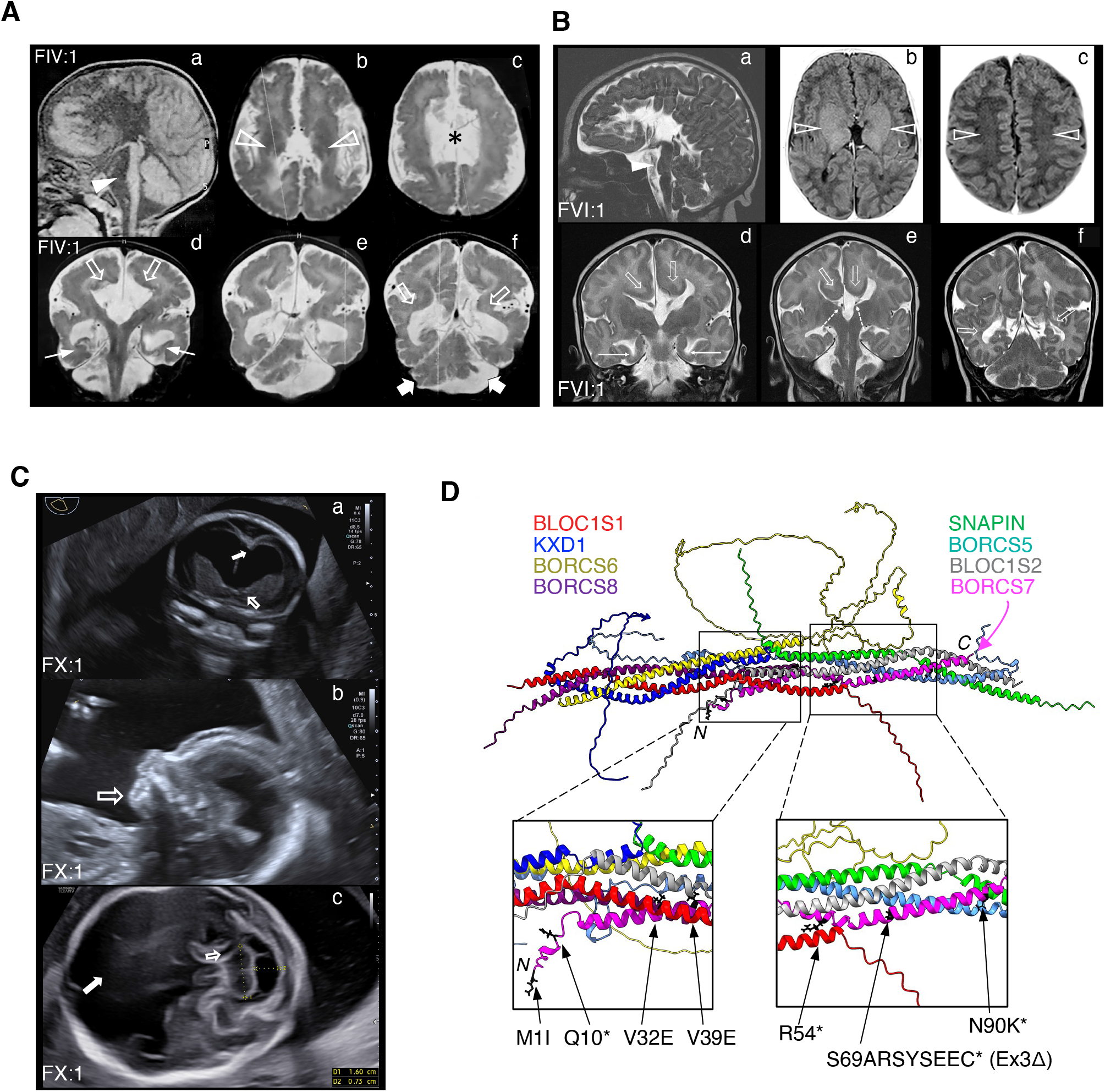
Clinical pedigrees, neuroimaging features, and structural characteristics of WT and variant BORCS7 proteins. **(A)** Brain MRI of FIV:1 illustrating the severe malformative neuroimaging phenotype. The individual shows extensive bilateral polymicrogyria and commissural agenesis associated with an interhemispheric cyst (asterisk, **c**). Marked pontine hypoplasia (arrowheads, **a**), absence of the expected myelination signal within the internal capsules (open arrowheads, **b**) and cerebellar hypoplasia with dysplasia (thick arrows, **f**) are also present. Coronal T2-weighted images (**d-f**) demonstrate cingulate hypoplasia and incomplete hippocampal rotation (arrows, **d**), together with bilateral periventricular heterotopia lining the lateral ventricular walls (open arrows, **d** and **f**). Additional findings include reduced white matter volume and incomplete opercularization. **(B)** Brain MRI of FVI:1. Midline sagittal T2-weighted image shows complete commissural agenesis. There is no corpus callosum. Note absence of the anterior commissure and hippocampal commissure; the medial hemispheric sulci radiate toward the cerebral hilum; note pons hypoplasia (solid arrowhead, **a**). Axial T1-weighted inversion recovery images show absence of hyperintensity in the anterior and posterior limbs of the internal capsules and in the centrum semiovale (open arrowheads, **b** and **c**) suggesting hypomyelination; note bilateral diffuse polymicrogyria involving the frontal lobes and the left Sylvian cortex. Coronal T2-weighted images show abnormal shaped hippocampi, caused by extension of the temporal horns deep into the parahippocampal gyri (arrows, **d**), the internal cerebral veins (dashed arrows, **e**) are separated by the high-riding tela choroidea, and continuous periventricular heterotopia lining the walls of the lateral ventricles (open arrows, **d-f**). **(C)** Cranial ultrasound of FX:1. **(a)** Transvaginal coronal view of the fetal brain, showing absence of the anterior interhemispheric fissure (solid arrow) and incomplete separation of the frontal lobes (open arrow), consistent with lobar holoprosencephaly. **(b)** Transabdominal sagittal view of the fetal profile, showing mild micrognathia (open arrow). **(c)** Transabdominal transcerebellar view of the fetal brain, showing absence of the anterior interhemispheric fissure (solid arrow) and cerebellar hypoplasia (open arrow). **(D)** Structure of human BORC predicted by AlphaFold Multimer. Subunits are shown in different colors, and *N*- and *C*-termini of BORCS7 are indicated. Close-up views show the positions of the variants in black.

### Plasmids

The plasmid pEGFP-N1 (6085-1; Addgene) was used to generate wild-type (WT) and variant BORCS7-HA constructs. The EGFP tag was substituted by an HA tag using Gibson Assembly (New England Biolabs). Mutations were introduced using the QuikChange II kit (Agilent) and confirmed by Sanger sequencing.

### Cells and assays

HEK293T and HeLa cells were from the American Type Culture Collection (ATCC). BORCS7 HeLa cells were previously described.^14^ Skin fibroblasts were cultured from ∼4-mm skin punch biopsies obtained from patient FIV:1 and their parent. A de-identified skin fibroblast line from a healthy donor (individual 85E0344) served as an experimental control.^31^ Cell culture, transfection using Lipofectamine 2000 (Invitrogen), MG132 proteasome inhibition, SDS-PAGE, immunoblotting, immunofluorescence microscopy, immunoprecipitation, LAMP1 distribution, and autophagy assays were conducted according to previously described protocols.^21,23,32^

### Antibodies and chemicals used in human cell studies

The following primary antibodies were used for immunoblotting (IB) and/or immunofluorescence microscopy (IF) (catalog numbers, sources, and working dilutions are in parentheses): rabbit anti-BORCS7 (PAB23142; Abnova; IB 1:1,000); rabbit anti-BORCS5 (17169-1-AP; Proteintech; IB; 1:1,000); rat anti-HA epitope (12158167001; Millipore; IB 1:1,000); rabbit anti-BLOC1S1 (from Michael N. Sack’s laboratory, NIH; IB 1:1,000); rabbit anti-BLOC1S7 (Snapin-148102; SYSY; IB 1:500); mouse anti-α-tubulin-HRP (sc-32293; Santa Cruz; IB 1:1,000); chicken anti-GFP (A10262; Invitrogen; IB 1:1,000); rabbit anti-BLOC1S5 (24015-1-AP; Proteintech; IB 1:1,000); mouse anti-LAMP1 (H4A3; Developmental Studies Hybridoma Bank; IF 1:500); rabbit anti-LC3B (3868; Cell Signaling; IB: 1:1,000; IF:200); mouse anti-GAPDH-HRP (sc-47724 HRP; Santa Cruz; IB 1:1,000). Secondary antibodies for IB and/or IF: HRP-conjugated goat anti-rat IgG (H+L) (112-035-003; Jackson Immuno Research; IB 1:5,000); HRP-conjugated goat anti-rabbit IgG (H+L) (111-035-003; Jackson Immuno Research; IB 1:5,000); Alexa Fluor 555-conjugated donkey anti-mouse IgG (A-31570; Thermo Scientific; IF 1:1,000); Alexa Fluor 488-conjugated goat anti-chicken IgG (A-11039; Thermo Scientific; IF 1:1,000). Cell edges were outlined by staining of actin with Alexa Fluor 647-conjugated phalloidin (A22287; Thermo Scientific; IF 1:400). MG132 proteasome inhibitor (HY-13259; MedChemExpress; 40 μM final concentration).

### qRT-PCR

Quantitative RT-PCR of *BORCS7* mRNA in transfected HeLa cells was conducted as previously described^21,32^ using the following primers: Forward 5’-CGACTGGAACGCCAGAGTCTCA - 3’; Reverse 5’-GCCTGACCTAGCAGCTCGGAGCTC-3’. As a control, the levels of *GAPDH* were detected using the following primers: Forward 5’-CATGTTCCAATATGATTCCACC-3’; Reverse 5’-GACTCCACGACGTACTC-3’.

### Cell spreading assay

To evaluate cell surface area, circular micropatterns were fabricated onto round 18-mm glass coverslips (see Supplementary data – Supplementary methods). The patterned coverslips were incubated with 50 μL of 40 μg/mL rhodamine-conjugated fibronectin (FNR01-A; Cytoskeleton) in PBS for 1 h at room temperature. Subsequently, the functionalized coverslips were transferred to 12-well plates, and 100,000 fibroblasts were seeded per well. After 4 h of incubation, cells were fixed with 4% paraformaldehyde (PFA) for 15 min and stained for F-actin to visualize cell boundaries.

### General zebrafish methods

WT *Danio rerio* (AB/TL strain) were maintained at 28°C with a 12 h light/dark cycle, following standard protocols.^33^ Embryos were raised at 28.5°C, collected, and staged according to established methods.^34^ All experimental procedures adhered to guidelines set forth by the Canadian Council for Animal Care and were approved by the local ethics committee of INRS. For immunohistochemical analyses, pigment formation was inhibited by adding 0.003% phenylthiourea (PTU) to the egg water at 24 h post-fertilization (hpf).

### Generation of *borcs7* F0 KO zebrafish and rescue experiments

Zebrafish *borcs7* F0 KO embryos were generated using the CRISPR-Cas9 system and three selected guide RNA (gRNA) target sequences, as described previously.^21,22^ Target sequences for gRNAs were chosen using CHOPCHOP (https://chopchop.cbu.uib.no/) and Integrated DNA technologies (IDT) (https://www.idtdna.com/site/order/designtool/index/CRISPR_PREDESIGN) design tools. Three gRNAs targeting exon 1, exon 2, and exon 3 of *borcs7* were selected based on this prediction, with higher priority given to those with fewer off-target effects. A mix of Cas9 and 3 gRNAs was prepared as described previously.^21,22^ Genotyping of *borcs7* mutant fish was performed by Sanger sequencing. The sequences of all primer sets are available upon request. Morphological analysis was performed under a Leica S6E stereoscope.

### Histological, immunofluorescence, and behavioral analyses in zebrafish larvae

Hematoxylin and eosin (H&E) staining of zebrafish head sections was performed as previously described^21,22^ on 3-day post-fertilization (dpf) larvae post-fixed in 10% formol (Chaptec). Phalloidin staining to visualize muscle fibers was carried out as previously described^21,22^ on 3 dpf larvae, after fixation in paraformaldehyde (PFA).

Motor axons were visualized by acetylated tubulin immunostaining as described previously^21,22^ on 3 dpf larvae post-fixed in Dent’s fixative (20% DMSO, 80% methanol). Apoptosis was assessed by cleaved Caspase-3 immunostaining as previously described^35^ on 3 dpf larvae post-fixed in PFA.

Neuromuscular junctions (NMJs) were visualized by co-immunostaining for SV2 and α-bungarotoxin as described previously^21,22^ on 3 dpf larvae post-PFA fixation. Quantification of presynaptic and postsynaptic puncta, as well as their colocalization per somite per fish, was performed on Z-stack images using the NMJ Analyser ImageJ macro.^36^

Locomotor activity was recorded using a Basler GenICam camera and analyzed with EthoVision XT 12 software (Noldus) to quantify the cumulative distance traveled during the 1 h 30 min light phase.

Lysosome immunostaining was performed on 3 dpf larvae post-fixed in 4% PFA overnight at 4°C. Following fixation, larvae were washed in PBS containing Tween-20 (PBST) for 1 h and subsequently incubated in PBS supplemented with 1 mg/mL collagenase for 75 min to remove the skin. Collagenase was removed by washing in PBST for 1 h. Larvae were then incubated overnight at 4°C in freshly prepared blocking solution containing anti-LAMP1 primary antibody (1:200; Abcam, ab24170). After washing, samples were incubated overnight at 4°C in blocking solution containing Alexa Fluor 488–conjugated secondary antibody (1:1,000; Invitrogen, A11008). The following day, larvae were washed extensively in PBST and mounted on glass slides. Slides were blinded prior to acquisition of Z-stack images using a Zeiss LSM780 confocal microscope (Carl Zeiss). Images were processed using ZEN software (Carl Zeiss).

### Quantification and statistics

Band intensities of BORC subunits in immunoblots from 3-4 independent experiments were quantified using Image Lab software (Bio-Rad) and normalized to α-tubulin or GAPDH. To assess LAMP1 distribution in HeLa cells, they were cultured on collagen-coated coverslips, imaged by laser-scanning confocal microscopy, and maximum-intensity projections of Z-stack images were generated. Lysosome distribution was quantified using shell analysis as previously described.^21,23,37^ Data from human cell experiments are presented as mean ± SD. Statistical analyses were performed using one-way analysis of variance (ANOVA) followed by appropriate multiple-comparison tests (Dunnett’s or Tukey’s). For comparisons between two groups, a paired Student’s t-test was used.

For quantification of the distribution of LAMP1 in confocal images of human fibroblasts, a line region of interest (ROI) 101 pixels wide (∼7.13 μm) was drawn in Fiji (ImageJ), along one half of each cell, extending from the nuclear edge to the plasma membrane (line length range: 56-78 μm). One line scan was performed per cell. LAMP1 fluorescence intensity along the line was measured using the “Plot Profile” function, and values were exported to Excel. Distance values were normalized to total line length to obtain fractional distances (0–1). LAMP1 intensity values were normalized to the total fluorescence intensity (sum) measured along the full line. For bar graphs, the fractional distance corresponding to the maximum LAMP1 intensity for each cell was plotted as mean ± SD, with individual cells shown as single data points. Statistical significance was assessed using one-way ANOVA followed by Dunnett’s multiple comparisons test.

For line-plot analysis, fractional distance and normalized intensity values from individual cells were processed in Python using the pandas and NumPy libraries. Fractional distances were rounded to two decimal places to generate x-values from 0 to 1 in 0.01 increments. When multiple intensity values corresponded to the same rounded fractional distance, their mean was calculated to yield a single y-value per x-value. Processed data were plotted using Matplotlib as mean (solid line) ± SD (shaded area).

For micropattern area calculations, the cell area was quantified using Fiji. Maximum-intensity projections were generated from Z-stack images and split into individual fluorescence channels. The actin channel used for cell segmentation was Gaussian-blurred (σ = 6 pixels) and automatically thresholded using the Minimum Error (MinError) method with a dark background. The resulting segmented region was used to determine cell area.

Zebrafish experiments were performed on independent biological replicates (N) from at least three different crossing tanks and “n” represents the number of larvae used per replicate. Data are presented as mean ± SEM. Statistical significance was determined using either the Mann–Whitney test or Student’s t-test, as appropriate based on data distribution.

All analyses were conducted using GraphPad Prism software (GraphPad Prism v10.5.0).

### Data availability

The data supporting the findings of this study are available from the corresponding authors upon reasonable request.

## Results

### Clinical spectrum of homozygous *BORCS7* variants

This study included 11 affected individuals from 10 unrelated families (FI–FX) encompassing nine distinct homozygous (FI-FIX) or compound heterozygous (FX) variants in *BORCS7* (NM_144591.5). All affected individuals were born to unaffected, heterozygous parents. The c.270-2A>G variant was identified in three unrelated families (FIII, FVII, and FVIII), suggesting a shared ancestral founder effect. Eight of the 11 individuals survived beyond the neonatal period, whereas the remaining three individuals suffered perinatal lethality [(one spontaneous fetal death (FII:2), one termination of pregnancy of a severely affected fetus (FX:1) and a neonatal death shortly after birth (FII:1)]. Genetic features are summarized below and in Supplementary Table 1.

The postnatal phenotype of BORCS7 deficiency is a severe neurodevelopmental disorder with broad interfamilial variability. Among the eight surviving individuals, global developmental delay (8/8), delayed or absent independent walking (8/8), intellectual disability (7/7 assessed), and delayed or absent speech (7/7 assessed) were universal. Neurological manifestations commonly included infantile hypotonia (5/8), spasticity or hypertonia (5/8), epilepsy or epileptiform EEG abnormalities (5/8), dystonia (5/8), myoclonus (3/8), and peripheral neuropathy (2/8). Systemic manifestations were also common, including feeding difficulties (6/8), failure to thrive (6/8), and postnatal microcephaly (4/8). The feeding issues were diverse, comprising dysphagia, feeding intolerance, gastroesophageal reflux, recurrent choking, and tube-feeding dependence. Ophthalmologic abnormalities were present (4/8), most commonly, impaired visual tracking or optic nerve pallor, whereas hearing was largely preserved, with only occasional abnormal screening results.

Postnatal brain MRI was available or reported in seven individuals; among the six for whom the age at first MRI was known, imaging was performed between 0-5 years. This imaging revealed a broad phenotypic spectrum, with two recurrent and partially overlapping patterns: brain malformation and delayed myelination. The most severe brain malformative pattern was observed in FIV:1 and FVI:1 (Fig. 1A,B), and included complete commissural or corpus callosum agenesis, extensive bilateral polymicrogyria, periventricular heterotopia, colpocephaly, interhemispheric cysts, pontine hypoplasia, and cerebellar hypoplasia/dysplasia. Additional abnormalities included reduced cerebral or white matter volume, incomplete hippocampal rotation, hypoplastic cingulate gyri, and variable brainstem and cerebellar hypoplasia/dysplasia. A second recurrent pattern was delayed myelination, documented or suspected in FIII:1, FIV:1, FV:1, FVI:1, and FVIII:1. This ranged from an isolated or mild supratentorial abnormality to delayed myelination occurring within the severe malformative phenotype. Notably, in FV:1, myelination subsequently normalized between 5-10 years of age. Additional findings outside these predominant patterns included a thin corpus callosum in FVIII:1 and coronal craniosynostosis in FIX:1, whereas the brain MRI was unremarkable in FI:1.

The three prenatal/neonatal-lethal cases represented the most severe clinical presentations associated with BORCS7 deficiency. Ultrasonography showed that, despite carrying different *BORCS7* variants, all exhibited severe prenatal CNS abnormalities, with ventriculomegaly and midline brain abnormalities as shared features. The two affected siblings from family FII had major cerebral malformations: FII:1 had prenatal ventriculomegaly, and postnatal cranial ultrasonography demonstrated left frontoparietal schizencephaly, complete agenesis of the corpus callosum, and absence of the septum pellucidum, whereas prenatal assessment of FII:2 identified holoprosencephaly, although detailed imaging findings were limited. The liveborn FII:1 proband also had multiple extracranial abnormalities, including arthrogryposis, cleft hand, foot deformity, and skeletal changes consistent with metaphyseal dysplasia, and died on day three of life following ventilator dependence. The affected FII:2 sibling was stillborn. The third case (FX:1) was an unrelated fetus with abnormalities detected during gestation (Fig. 1C). Ultrasound examination showed severe bilateral ventriculomegaly, absent cavum septi pellucidi with apparent interhemispheric fusion consistent with a lobar holoprosencephaly, suspected corpus callosum dysgenesis, and cerebellar and vermian hypoplasia. Mild micrognathia and persistent abnormal limb posturing suggested reduced fetal movement. The pregnancy was terminated.

Taken together, these findings demonstrate that homozygous or compound heterozygous *BORCS7* variants are associated with a phenotypic spectrum ranging from lethal prenatal developmental disease to a severe childhood-onset developmental encephalopathy characterized by profound developmental impairment, motor dysfunction, epilepsy, feeding difficulties, with variable structural brain malformations and white matter abnormalities.

### Molecular characteristics of *BORCS7* variants

Exome or genome sequencing identified homozygous (FI:1 through FIX:1) or compound heterozygous (FX:1) *BORCS7* variants in all 11 affected individuals, with heterozygous carrier status confirmed in the unaffected parents available for testing. The cohort comprised of two missense variants [c.95T>A (p.Val32Glu) (FI:1) and c.116T>A (p.Val39Glu) (FIX:1)], two nonsense variants [c.28C>T (p.Gln10Ter) (FVI:1) and c.160C>T (p.Arg54Ter) (FII:1 and FII:2)], one start-loss variant [c.3G>C (p.Met1?) (FV:1)], three canonical splice-site variants [c.248+2T>C (FIV:1), c.270-2A>G (FIII:1, FVII:1 and FVIII:1), and c.204+2T>A (FX:1)], and a multiexon deletion encompassing exons 2–5 (c.142-29_321+34del) (FX:1). The missense variants p.Val32Glu and p.Val39Glu are predicted to produce a full-length protein with one non-conservative amino acid substitution each, whereas the nonsense variants p.Gln10Ter and p.Arg54Ter introduce premature termination codons that result in nonsense-mediated mRNA decay or severely truncated proteins (Supplementary Fig. 1C). The start-loss variant p.Met1? disrupts the first of two consecutive methionine residues, which is not evolutionarily conserved (Supplementary Fig. 1A,B). The mutated codon would encode an isoleucine; however, because translation initiates downstream of this codon, it is not incorporated into the resulting protein. Analysis of translation initiation sequences predict a shift in initiation from Met1 to Met2, increasing the probability of Met2 usage from 28% to 70% (https://atgpr.dbcls.jp/). The canonical splice-site variants c.248+2T>C, c.270-2A>G and c.204+2T>A are predicted to cause abnormal splicing (https://spliceailookup.broadinstitute.org/). Consistent with this prediction, RT-PCR and cDNA sequencing showed that c.248+2T>C causes complete skipping of exon 3 (Supplementary Fig. 2A), resulting in an out-of-frame transcript (denoted Ex3Δ) and the creation of a novel stop codon after the addition of eight extraneous amino acids (predicted p.Ser69AlafsTer9) (Fig. 1D, Supplementary Fig. 1C). Variant c.270-2A>G was also predicted to generate a frameshifted transcript introducing a premature termination codon (p.Asn90LysfsTer2), and c.204+2T>A was predicted to cause in-frame skipping of exon 2 (p.Leu48_Asp68del) (Fig. 1D, Supplementary Fig. 1C), although these were not experimentally verified by cDNA sequencing. The multiexon deletion was predicted to result in a frameshift affecting Leu48 with a consequent insertion of nine new amino acids, followed by a termination codon (p.Leu48ValfsTer10).

All variants are absent or extremely rare in population databases, and all but p.Met1? are predicted to be deleterious, damaging, disease-causing or pathogenic by multiple computational algorithms (Supplementary Table 1). The p.Met1? variant is predicted to be potentially deleterious by CADD_Phred and disease-causing by MutationTaster, but tolerated/benign by SIFT and benign by MetaRNN (Supplementary Table 1).

Human *BORCS7* encodes a 106-amino acid, 11,695-Da protein known as BLOC-1-related complex subunit 7 (BORCS7) (UniProt Q96B45) (also known as diaskedin).^7,8^ BORCS7 is a component of the hetero-octameric BORC, which regulates lysosomal vesicle dynamics.^7,8^ Structural studies and AlphaFold predictions indicate that BORCS7 is predominantly α-helical and assembles with other BORC subunits through coiled-coil interactions^8,21,38,39^ (Fig. 1D). Most of the BORCS7 variants described here, except for p.Met1? and p.Gln10Ter, affect the α-helical region (Fig. 1D) and are therefore likely to destabilize BORCS7 and/or impair its assembly into the BORC complex.

### Expression and assembly of BORCS7 variant proteins

To assess the properties of BORCS7 protein variants, we used a heterologous expression system in which WT and mutant BORCS7 proteins bearing a C-terminal HA tag were expressed by transient transfection of HEK293T cells, as previously described for other BORC subunit variants.^21,22,23^ Five variants were selected for this analysis: c.95T>A (p.Val32Glu) (denoted V32E), c.160C>T (p.Arg54Ter) (R54*), c.248+2T>C (Ex3Δ), c.270-2A>G (p. p.Asn90LysfsTer2) (N90K*), and c.3G>C (p.Met1?) (M1Δ). We excluded c.28C>T (p.Gln10Ter) because it is predicted to encompass very little of the native BORCS7 protein. The c.116T>A (p.Val39Glu), c.204+2T>A, and exon 2-5 deletion variants were not included in the functional characterization because they were identified after completion of the functional studies. The SDS-PAGE and immunoblot analyses showed that the V32E and M1Δ variants were expressed at levels comparable to WT, whereas the R54*, N90K*, and Ex3Δ variants were detected at markedly reduced levels (Fig. 2A,B). Prolonged treatment with the proteasome inhibitor MG132 significantly increased the abundance of the N90K* protein (Fig. 2C,D), indicating that the low levels of this protein are largely due to proteasomal degradation. In contrast, MG132 treatment caused little or no rescue of the R54* and Ex3Δ variants (Fig. 2C,D).

**Figure 2.**
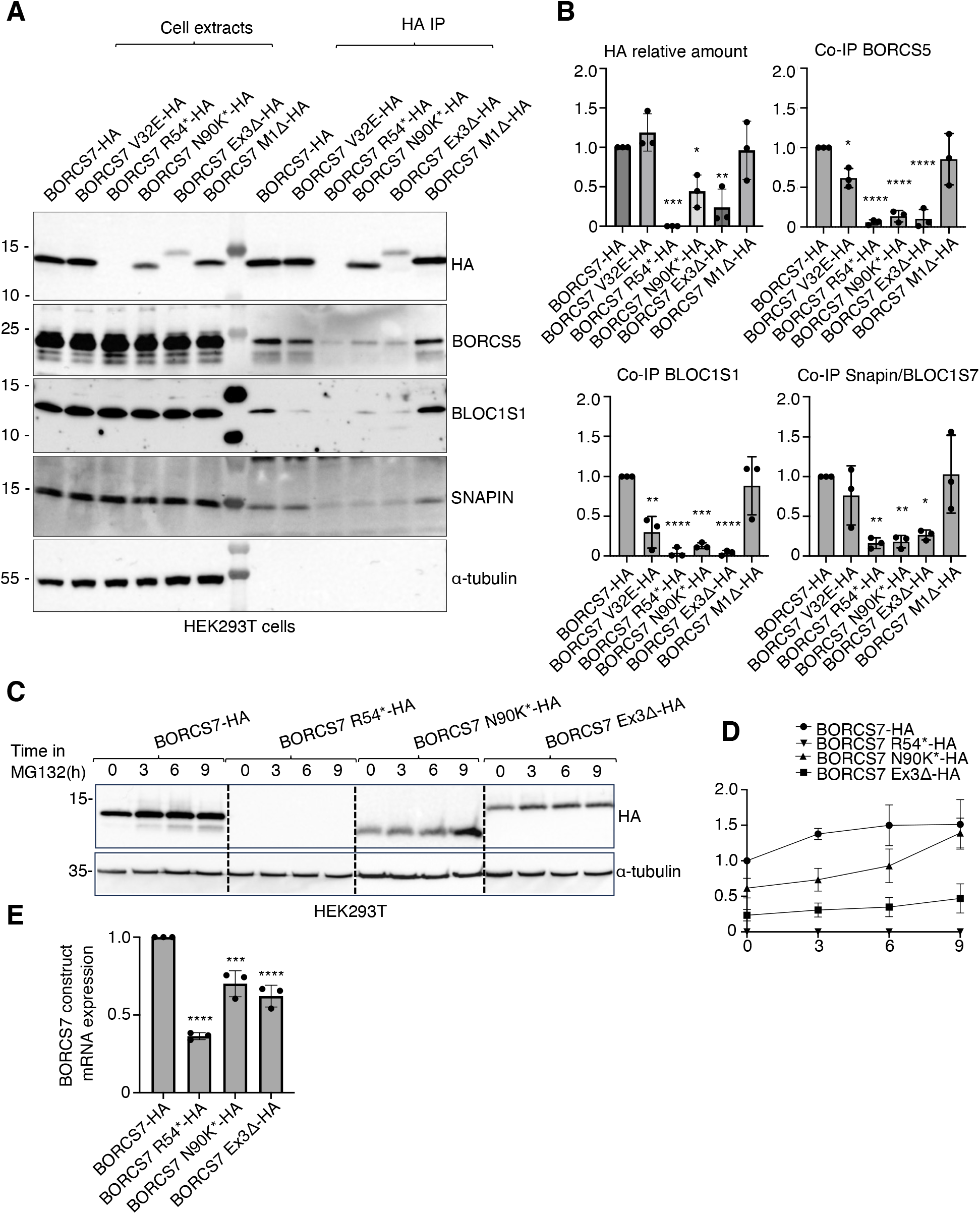
BORCS7 variants reduce the levels and assembly of BORC subunits. **(A)** HEK293T cells were transfected with plasmids encoding the indicated HA-tagged constructs and subjected to immunoprecipitation with an antibody to the HA epitope. Cell extracts (10%) and immunoprecipitates (HA IP) were analyzed by SDS-PAGE and immunoblotting (IB) for the HA epitope, endogenous BORCS5, BLOC1S1, SNAPIN, and α-tubulin (control). The positions of molecular mass markers (in kDa) are indicated on the left. Despite being predicted to be shorter (as confirmed by cDNA sequencing), the Ex3Δ variant exhibited slower electrophoretic mobility, suggesting altered conformation or post-translational modification affecting SDS-PAGE migration. **(B)** Quantification from three independent experiments such as that shown in panel A. Values are the mean ± SD. Statistical significance was calculated by one-way ANOVA followed by multiple comparisons using Dunnett’s test. \**P*< 0.05; \*\**P*< 0.01; \*\*\**P*<0.001; \*\*\*\**P*<0.0001. **(C)** HEK293T cells were transiently transfected with plasmids encoding the indicated HA-tagged BORCS7 variants and treated with 40 μM of the proteasomal inhibitor MG132 for the indicated times, lysed, and immunoblotted for the HA epitope and α-tubulin (loading control). The positions of molecular mass markers (in kDa) are indicated on the left. **(D)** Quantification from three independent experiments such as those shown in panel C. Values are the mean ± SD. **(E)** HEK293 cells were transfected with the indicated constructs and the relative mRNA level for each *BORCS7* variant was quantified by qRT-PCR using primers complementary to the initial part (5’-CGACTGGAACGCCAGAGTCTCA-3’) and middle region of the construct (5’-GCCTGACCTAGCAGCTCGGAGCTC-3’). SYBR Green was used as the detection method. Bars represent the mean ± SD from the data points indicated in the figure, all relative to the corresponding WT control. Statistical significance was calculated by one-way ANOVA followed by multiple comparisons using Dunnett’s test. \*\*\**P*<0.001; \*\*\*\**P*<0.0001.

Real-time qRT-PCR showed that the R54*, N90K*, and Ex3Δ variant mRNAs were expressed at lower levels compared with WT, suggesting that that these mRNAs may be subject to nonsense-mediated decay (NMD) (Fig. 2E). Together with the MG132 inhibition results, these experiments indicated that the lower expression levels of the R54*, N90K*, and Ex3Δ variants are due to a combination of NMD and proteasomal degradation.

To determine whether the BORCS7 variants impair BORC assembly, we assessed their ability to co-immunoprecipitate endogenous BORC subunits. HEK293T cells were transiently transfected with HA-tagged WT or variant BORCS7 constructs, followed by HA immunoprecipitation and SDS-PAGE/immunoblot analysis for the endogenous BORC subunits BORCS5, BLOC1S1 (BORCS1), and SNAPIN (BORCS3). All variants, except for M1Δ, exhibited reduced co-immunoprecipitation of BORC subunits compared with WT BORCS7 (Fig. 2A,B). The reduced recovery of BORC subunits with the R54*, N90K*, and Ex3Δ variants may reflect impaired BORC assembly and/or their markedly lower protein abundance.

Because the V32E variant is expressed at levels comparable to WT, its reduced interaction with the other BORC subunits indicates a specific defect in complex assembly. Indeed, a hydrophobicity plot of the predicted AlphaFold structure shows that the N-terminal regions of each subunit play a critical role in its assembly.^8,21,38,39^ The structure shows an internal hydrophobic surface formed by the eight BORC subunits into which BORCS7 V32 is centrally positioned (Supplementary Fig. 3). This residue is predicted to make direct contact with (or come within 4 Å of) BORCS8 V13 and BLOC1S2 L52. Substitution of the hydrophobic BORCS7 V32 residue to a negatively charged E residue likely interferes with BORCS7 assembly into the full complex by weakening the association of its N-terminal domain with the hydrophobic pocket.

### Lysosome distribution and autophagic defects in cells rescued with BORCS7 variants

To investigate the activity of the BORCS7 variants, we performed rescue experiments in BORCS7-knockout (KO) HeLa cells. Loss of BORCS7 is known to redistribute lysosomes toward the perinuclear region^14,18,40^ (Fig. 3A,C) due to impaired coupling to kinesin motor proteins.^7,40^ Transient expression of the WT and M1Δ variants completely restored the distribution of lysosomes to the peripheral cytoplasm (Fig. 3B,C). In contrast, the HA-tagged V32E, R54*, N90K*, and Ex3Δ variants were significantly impaired in their ability to rescue the peripheral distribution of lysosomes (Fig. 3B,C). These observations indicated that all variants except M1Δ impair BORCS7-dependent lysosome dispersal.

**Figure 3.**
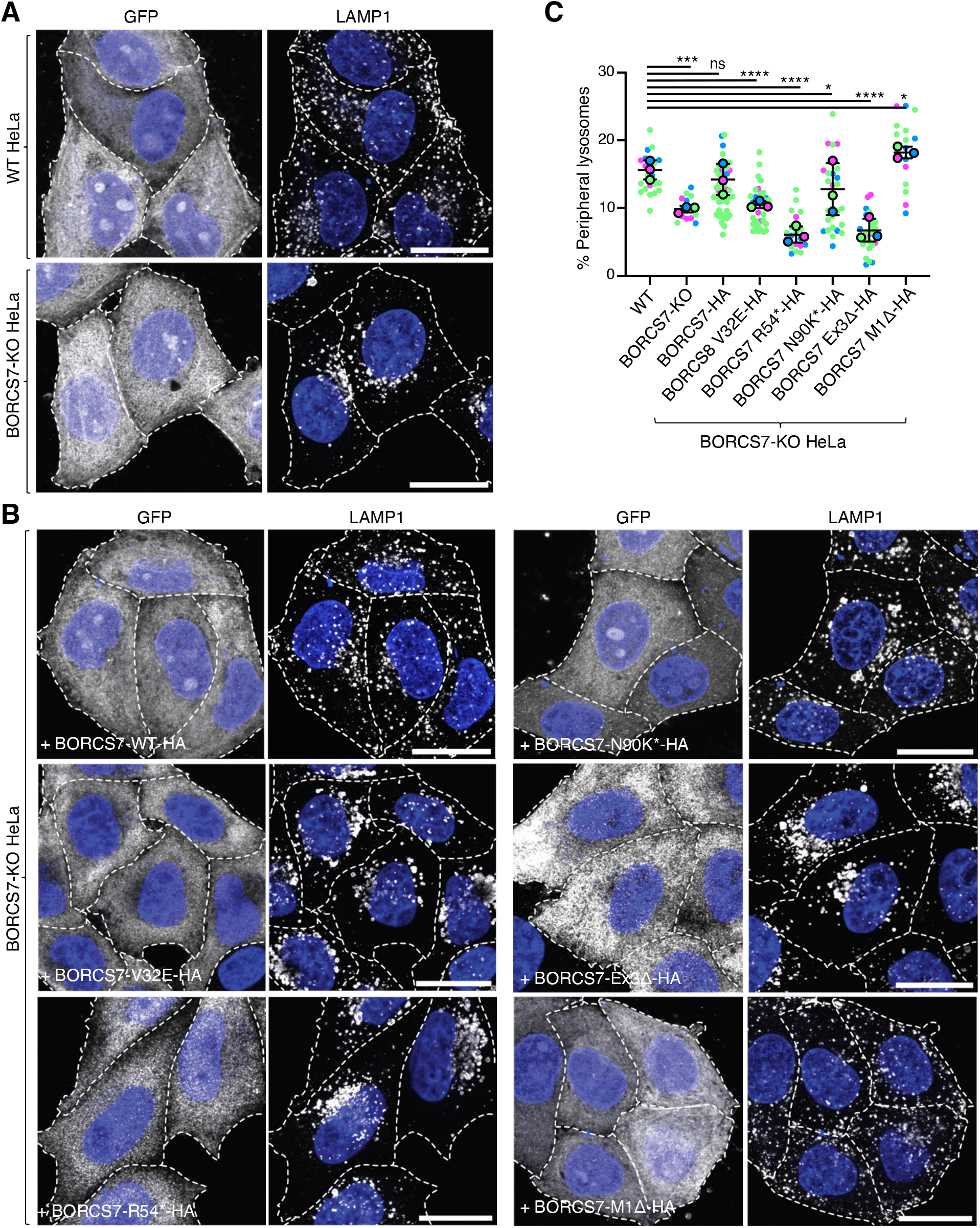
Lysosome dispersal activity of BORCS7 variants expressed in HeLa cells. **(A)** WT and BORCS7 KO HeLa cells were transiently transfected with a plasmid encoding GFP, fixed, permeabilized, and immunostained for the endogenous lysosomal protein LAMP1. Nuclei were labeled with DAPI (blue). Cells were imaged by confocal fluorescence microscopy. Cell edges were stained with fluorescent phalloidin (not shown) and indicated by the dashed lines. Scale bars: 20 μm. **(B)** BORCS7 KO HeLa cells were transiently co-transfected with plasmids encoding the indicated HA-tagged constructs and GFP, and immunostained for GFP and endogenous LAMP1 as described for panel A. Scale bars: 20 μm. **(C)** Quantification by shell analysis^37^ of peripheral LAMP1 signal in HeLa cells from three independent experiments such as those shown in panels A and B. Data are represented as SuperPlots^46^ showing the individual data points, the mean from each experiment, and the mean ± SD of the means. Statistical significance was calculated by one-way ANOVA followed by multiple comparisons using Dunnett’s test. \**P*< 0.05; \*\*\**P*< 0.001; \*\*\*\**P*< 0.0001; ns = not significant.

Disruption of BORCS7 or other BORC subunits has also been shown to increase levels of the autophagy marker LC3B due to impaired HOPS-mediated lysosome–autophagosome fusion.^14,21,22,23^ (Fig. 4A,C). Rescue experiments showed that re-expression of WT, N90K*, or M1Δ BORCS7-HA reduced LC3B puncta to WT levels in BORCS7 KO cells, whereas re-expression of V32E, R54* or Ex3Δ resulted in partial or no restoration of normal LC3B levels (Fig. 4B,C).

**Figure 4.**
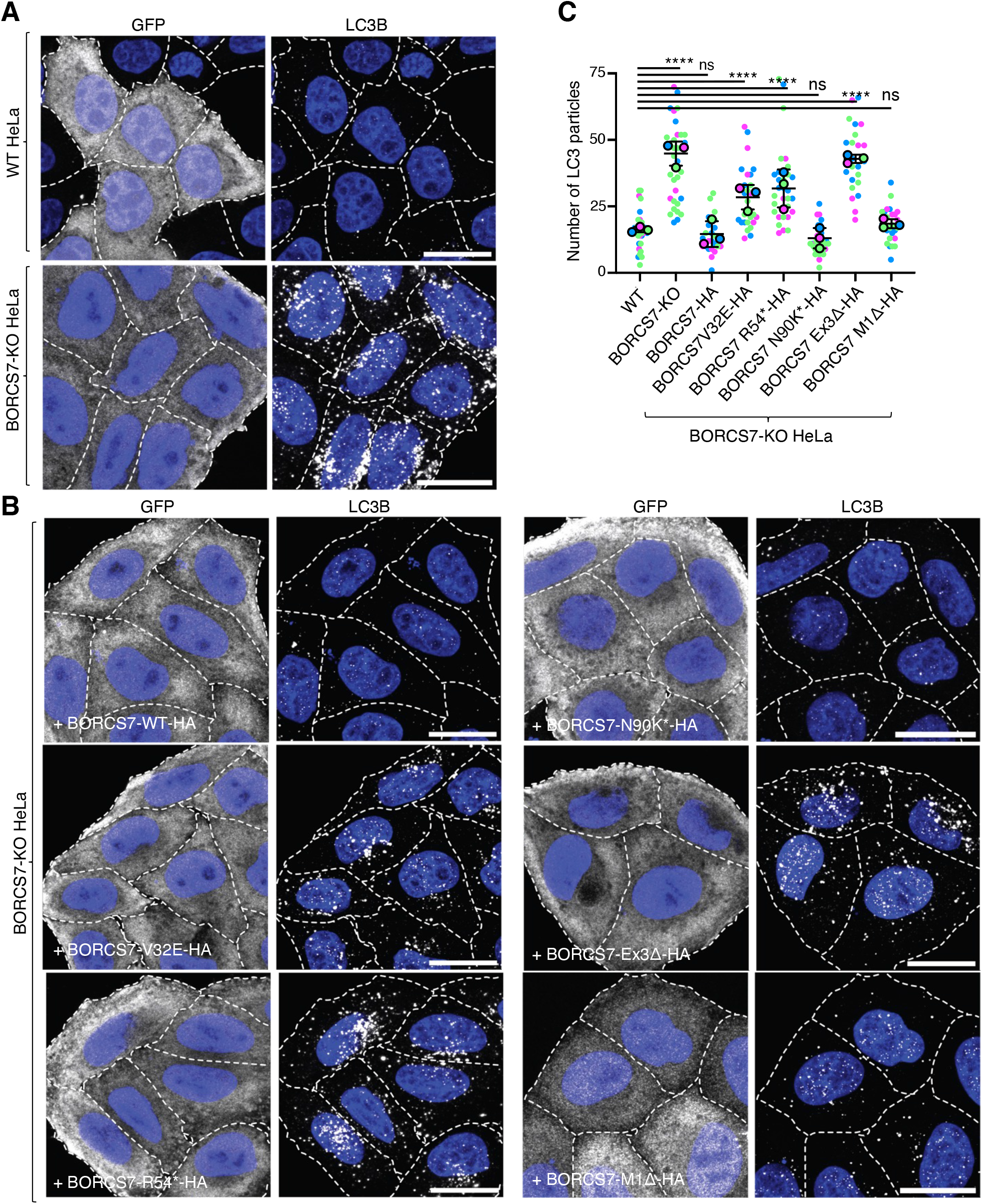
Autophagy-promoting activity of BORCS7 variants expressed in HeLa cells. **(A)** WT and BORCS7 KO HeLa cells were transiently transfected with a plasmid encoding GFP, fixed, permeabilized, and immunostained for the endogenous autophagy protein LC3B and overexpressed GFP. Nuclei were labeled with DAPI (blue). Cells were imaged by confocal fluorescence microscopy. Cell edges were outlined based on background fluorescence (dashed lines). Scale bars: 20 μm. **(B)** BORCS7 KO cells were transiently co-transfected with plasmids encoding the indicated HA-tagged BORCS7 constructs and GFP (to identify transfected cells). Cells were immunostained for LC3B and GFP as described for panel A. Scale bars: 20 μm. **(C)** Quantification of LC3B puncta per cell in BORCS7 KO HeLa cells expressing BORCS7 variants from three independent experiments such as those shown in panels A and B. Data were represented as SuperPlots^46^ showing the individual data points, the mean from each experiment, and the mean ± SD of the means. Statistical significance was calculated by one-way ANOVA followed by multiple comparisons using Dunnett’s test. \*\*\*\**P*<0.0001; ns = not significant.

Together, these assays revealed a spectrum of functional deficits among the BORCS7 disease-associated alleles (Supplementary Table 2). The truncating R54* and Ex3Δ variants, and missense V32E variant, caused the most severe defects, disrupting BORC function in both lysosome positioning and autophagy. The N90K* variant impaired lysosome positioning but did not detectably affect autophagy activity. In contrast to all the others, the M1Δ variant behaved like the WT protein, exhibiting normal activity in both assays.

### Lysosome distribution, autophagic, and cell spreading defects in patient fibroblasts

Skin fibroblast cultures were only available from FIV:1 (Ex3Δ) and their heterozygous parent. To assess BORC assembly and function, SDS-PAGE followed by immunoblotting was performed on fibroblast lysates from the patient and their parent, alongside fibroblasts from an unrelated unaffected control. Blots were probed for the endogenous BORC-specific subunits BORCS7 and BORCS5 (myrlysin), the shared BORC/BLOC-1 subunit BLOC1S1, and the BLOC-1-specific subunit BLOC1S5 (muted).^8^ We observed that BORCS7 levels were partially reduced in the parent and virtually undetectable in FIV:1 compared with the control (Fig. 5A,B). BORCS5 showed a similar pattern, with reduced expression in the parent and an even greater reduction in FIV:1 (Fig. 5A,B). BLOC1S1 expression was normal in the parent but decreased in FIV:1 (Fig. 5A,B). In contrast, levels of BLOC1S5 were similar across all three fibroblast cultures (Fig. 5A,B). Together, these findings indicate that exon 3 deletion abolishes BORCS7 expression in the patient fibroblasts and secondarily reduces other BORC subunits (BORCS5 and BLOC1S1), likely due to impaired complex assembly and consequent degradation of unassembled components.^7,11,23^ By contrast, BLOC-1 remains unaffected, consistent with the fact that BORCS7 is a component of BORC but not BLOC-1.^8^ The partially reduced levels of BORCS7 and BORCS5 in the parent do not appear to be pathogenic, as he exhibits no disease symptoms.

**Figure 5.**
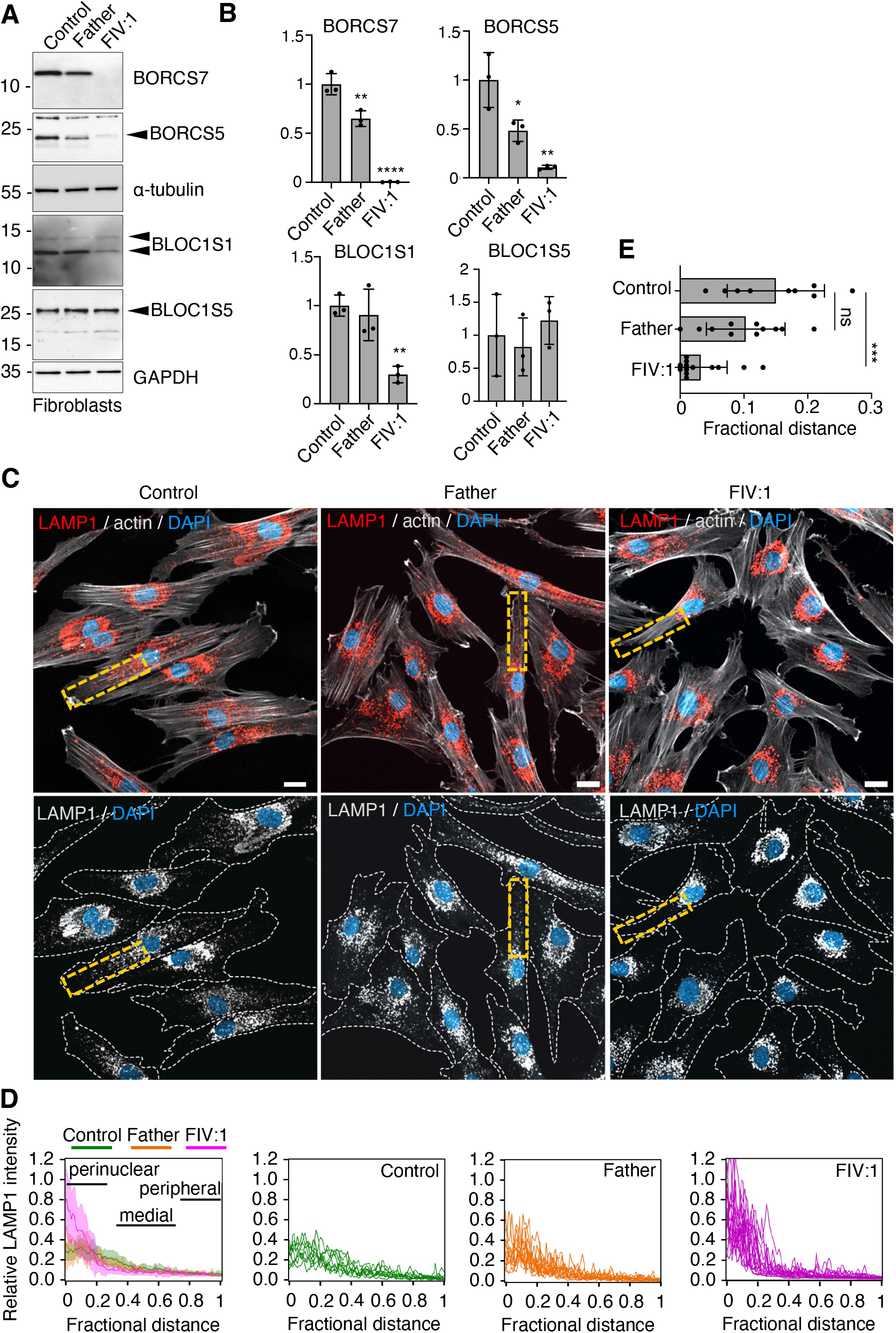
Diminished BORC subunit expression and lysosome dispersal in BORCS7-variant human fibroblasts. **(A)** Skin fibroblast cultures from one unrelated control, the unaffected FIV parent and their affected FIV:1 child were analyzed by SDS-PAGE and immunoblotting for the endogenous BORCS7 and BORCS5 subunits of BORC, BLOC1S1 (BORCS1) subunit shared by BORC and BLOC-1, and BLOC1S5 (muted) subunit specific of BLOC-1. α-tubulin and GAPDH were used as loading controls. The positions of molecular mass markers (in kDa) are indicated on the left. **(B)** Quantification of the indicated protein levels from three independent experiments such as that shown in panel A. Values are the mean ± SD from the number of data points shown on the figure. Statistical significance was calculated by one-way ANOVA followed by multiple comparisons using Dunnett’s test. \**P*<0.05; ** *P*<0.01; **** *P*<0.0001. **(C)** The same fibroblasts analyzed in panel A were fixed, permeabilized and immunostained for the endogenous lysosomal protein LAMP1. Nuclei were labeled with DAPI (blue) and actin by staining with fluorescent phalloidin. Scale bars: 20 μm. **(D)** LAMP1 intensity was measured along regions like the ones in the orange rectangles in panel C. For each line scan, LAMP1 intensity values were normalized to total LAMP1 signal, and distance values along the line were normalized to total line length (to get fractional distance). Values from control (green), parent (orange), and FIV:1 patient (magenta) fibroblasts were plotted together as mean (solid line) ± SD (shaded color) (left graph). Line graphs to the right display plots of individual cells (solid lines) for each cohort (*n* = 9 for control, *n* =13 for parent, and *n* =18 for FIV:1 patient). **(E)** Bar graph representation of the data in panel D, with fractional distance at the maximum LAMP1 intensity for each individual line scan plotted as mean ± SD. Dots indicate values for individual cells. Statistical significance was determined using one-way ANOVA with Dunnett’s multiple comparisons test. \*\*\**P*<0.001, ns = not significant. *n* denotes the number of measurements (replicates) per experiment.

Next, we analyzed lysosome distribution in these fibroblasts using immunofluorescence microscopy for endogenous LAMP1 and line-scan quantification. In FIV:1 fibroblasts, lysosomes were more perinuclear, in contrast to the more dispersed pattern observed in fibroblasts from the parent and control cells (Fig. 5C-E). These findings are consistent with the inability of the Ex3Δ mutant to mediate lysosome dispersion in the heterologous expression system (Fig. 3B,C).

Staining for the autophagy marker LC3B revealed comparable basal (fed) levels in control, parent, and FIV:1 fibroblasts (Fig. 6A,B). However, after a 2-h starvation period, LC3B levels were significantly elevated in FIV:1 fibroblasts compared with control and parent fibroblasts (Fig. 6A,B). Consistent with these observations, immunoblot analysis revealed increased levels of the membrane-bound LC3B-II form in FIV:1 fibroblasts under starvation, but not fed, conditions compared with control and parent cells (Fig. 6C,D). These results indicate that FIV:1 fibroblasts exhibit an autophagic defect that becomes apparent upon induction of autophagy by starvation. This is in contrast to KO of BORCS7 (Fig. 4) or other BORC subunits,^14,20,21^ which leads to defective autophagy even under fed conditions, suggesting that FIV:1 fibroblasts may retain partial BORC activity or that basal autophagy levels in fibroblasts are inherently low under nutrient-rich conditions.

**Figure 6.**
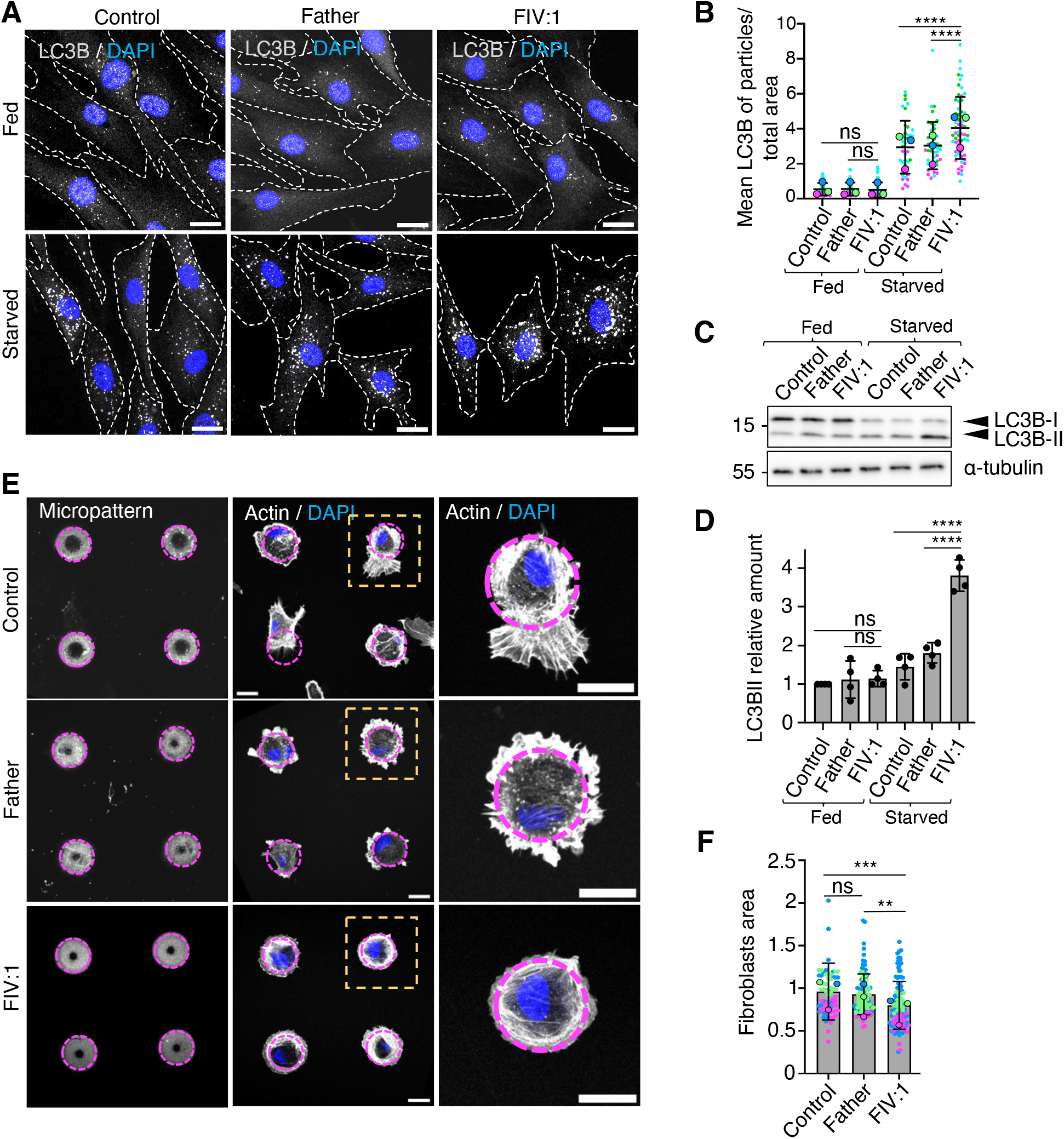
Impaired autophagy and cell spreading in BORCS7 variant fibroblasts. **(A)** Skin fibroblasts from an unrelated control, the unaffected FIV parent, and their affected FIV:1 child were plated on coverslips. After 24 h, fibroblasts were either left in complete medium (fed) or nutrient-starved for 2 h in EBSS (starved). Fibroblasts were then fixed and stained for endogenous LC3B (grayscale), and nuclei were labeled with DAPI (blue). Imaging was done by confocal fluorescence microscopy. Scale bars: 20 μm. **(B)** SuperPlot^46^ representing the mean intensity of LC3B particle staining divided by the cell area in cells like the ones in panel A. Statistical significance was calculated by one-way ANOVA followed by multiple comparisons using Tukey’s test (*N* = 2; *n* = 25-41 for each condition). \**P*<0.05; \*\*\**P*< 0.001. **(C)** Extracts from fibroblasts like the ones shown in panel A were analyzed by SDS-PAGE and immunoblotting for endogenous LC3B (cytosolic I and membrane-bound II forms). α-tubulin was used as loading control. The positions of molecular mass markers (in kDa) are indicated on the left. **(D)** Quantification of LC3B-II levels from four independent experiments such as those shown in panel C. Values are the mean ± SD. Statistical significance was calculated by one-way ANOVA followed by multiple comparisons using Dunnett’s test. \*\*\*\**P*<0.0001; ns = not significant. **(E)** Skin fibroblasts from an unrelated control, the unaffected FIV parent, and their affected FIV:1 child were plated on coverslips micropatterned with 30-μm-diameter rhodamine-fibronectin-coated circles (dotted magenta outline). Cells were stained with fluorescent phalloidin to visualize F-actin and with DAPI to label nuclei, then imaged by confocal fluorescence microscopy. Four representative circles are shown in the left and middle columns, with higher-magnification views of the boxed regions presented in the right column. Scale bars: 20 μm. **(F)** The area of individual fibroblasts on fibronectin micropatterns was quantified using Fiji. Statistical significance was calculated by one-way ANOVA followed by multiple comparisons using Tukey’s test (*N* = 2; *n* = 38-55 fibroblasts for each genotype). *** *P*<0.001; \*\*\*\**P*<0.0001; ns = not significant. *N* denotes the number of independent experiments and *n* the number of measurements (replicates) per experiment.

Finally, we observed an additional phenotype in FIV:1 fibroblasts: less cell spreading than control and parent fibroblasts when seeded on a circular micropattern of fibronectin (Fig. 6E,F). This is consistent with the previous observation that BORCS5 KO reduces spreading of HeLa cells.^7^

Taken together, these experiments demonstrated that fibroblasts from FIV:1 exhibit cellular phenotypes consistent with impaired BORC function.

### Zebrafish *borcs7* KO leads to neurodevelopmental and lysosomal defects

Next, we performed experiments with zebrafish to investigate the role of BORCS7 in neurodevelopment. The zebrafish genome encodes a single *borcs7* ortholog that is highly conserved among species (75 % nucleotide and 81 % amino-acid identity with human *BORCS7/*BORCS7) (Supplementary Fig. 4A). Biallelic mutation of *borcs7* was induced in injected embryos (F0 generation) using CRISPR-Cas9 editing, resulting in a *borcs7* KO zebrafish (Supplementary Fig. 4B).

At the gross morphological level, *borcs7* F0 KO larvae displayed pronounced edema and curvature of the body axis at 3 days post-fertilization (dpf) (Fig. 7A). Quantitative analysis revealed significant reductions in overall body length, eye area, and head size in *borcs7* F0 KO larvae compared with WT controls at 3 dpf (Fig. 7B-D). These developmental defects persisted at 5 dpf (Supplementary Fig. 4C-F).

**Figure 7.**
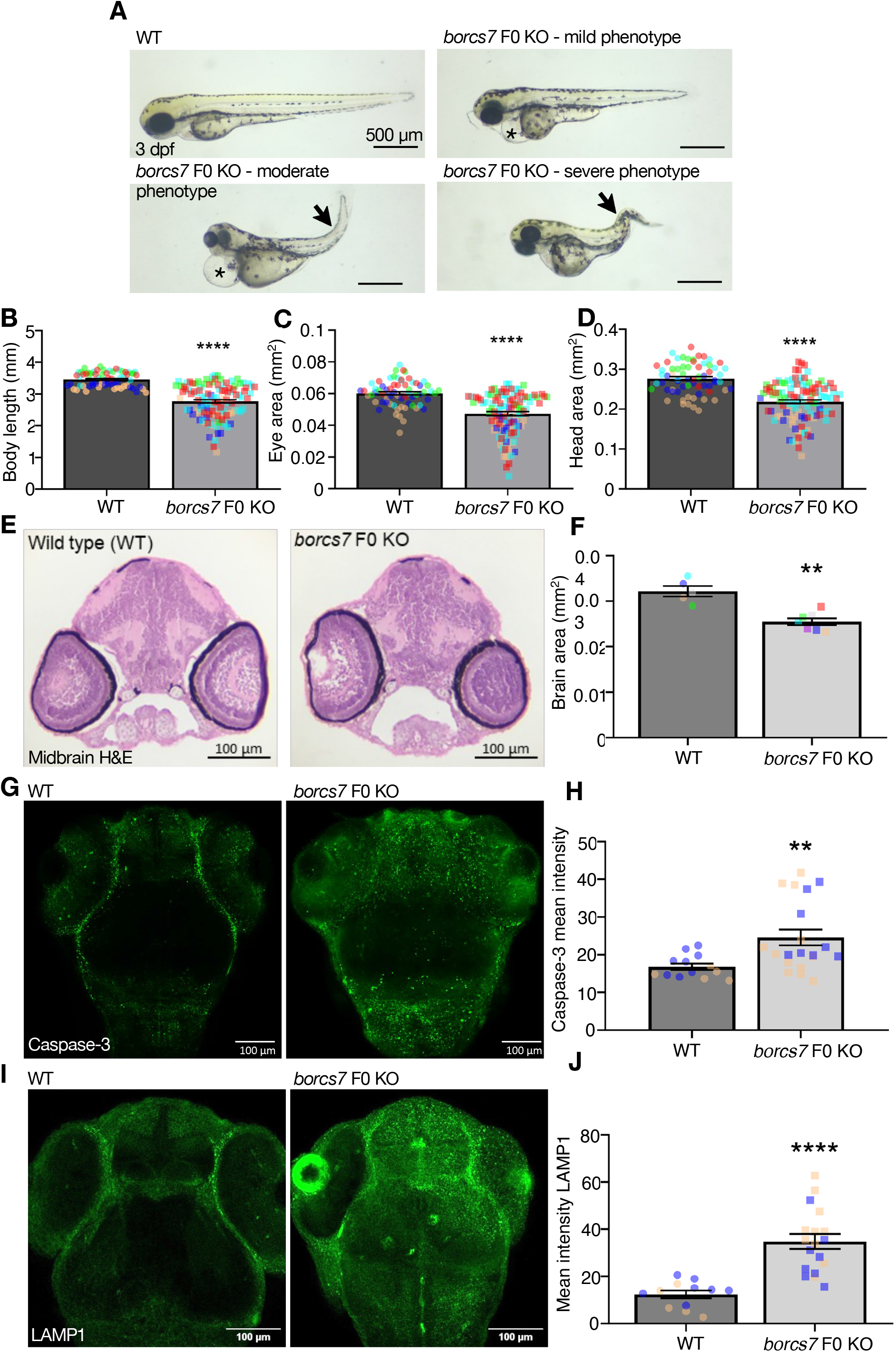
*borcs7* knockout impairs development and lysosomal function in zebrafish. **(A)** Morphology of *borcs7* F0 KO compared to WT zebrafish larvae at 3 days post-fertilization (dpf). Scale bar: 500 μm. Arrows show curvature and asterisks show edema. **(B-D)** Quantification of body length (B), eye size (C) and head size (D) of WT (*n* = 26) and *borcs7* F0 KO (*n* = 48) 3-dpf larvae (*N* = 5). **(E)** Hematoxylin and eosin staining of midbrain section of WT and *borcs7* F0 KO larvae at 3 dpf. Scale bar: 100 μm. **(F)** Quantification of brain area in WT (*N* = 7) and *borcs7* F0 KO (*N* = 5) larvae from images like the ones in panel E. **(G)** Caspase-3 immunostaining in brain dorsal view of 3-dpf larvae. Scale bar: 100 μm. **(H)** Quantification of mean intensity of caspase-3 in brain from images like the ones in panel G reveals an increase of apoptosis activity in *borcs7* F0 KO (*N* = 2, *n* = 20) compared to WT (*N* = 2, *n* = 13) 3-dpf larvae. **(I)** LAMP1 immunostaining of lysosomes in brain dorsal view from 3-dpf larvae. Scale bar: 100 μm. **(J)** Quantification of LAMP1 mean intensity from images like the ones in panel I reveal an increase of LAMP1 immunostaining in brain from *borcs7* F0 KO (*N* = 2, *n* = 18) compared to WT (*N* = 2, *n* = 12) 3-dpf larvae. In all quantifications, data are represented as the individual data points and with a different color for each experiment, and the mean ± SEM of the means. Statistical significance was calculated by Mann-Whitney test. \*\**P*<0.01; \*\*\*\**P*<0.0001. *N* denotes the number of independent experiments and *n* the number of measurements (replicates) per experiment.

To assess the impact of *borcs7* loss on brain development, we performed hematoxylin and eosin (H&E) staining on brain sections. At 3 dpf, *borcs7* F0 KO larvae exhibited a marked reduction in brain area relative to WT larvae, indicative of delayed neurodevelopment or microcephaly (Fig. 7E,F). To investigate the underlying mechanisms contributing to this phenotype, we examined apoptosis and lysosomal organization using cleaved caspase-3 and LAMP1 immunostaining, respectively, at 3 dpf. We observed a significant increase in caspase-3 signal in the brains of *borcs7* F0 KO larvae compared with WT (Fig. 7G,H), indicating elevated levels of apoptosis that may account for the reduced brain size. Furthermore, LAMP1 staining was increased and abnormally distributed in KO larvae (Fig. 7I,J), suggesting dysregulation of lysosomal biogenesis and organization.

Collectively, these results suggest that lysosomal dysfunction resulting from Borcs7 deficiency may trigger increased apoptosis, thereby contributing to impaired brain development and microcephaly.

### Zebrafish *borcs7* KO leads to neuromuscular defects

At 5 dpf, *borcs7* KO larvae also displayed a significant reduction in locomotor activity, as measured by free-swimming behavior, compared with WT controls (Fig. 8A,B). To explore the underlying cause of this motility defect, we assessed neuromuscular development at 3 dpf. *Borcs7* F0 KO larvae exhibited a pronounced decrease in both dorsal and ventral myotome areas (Fig. 8C,D), accompanied by shorter and less branched motor axons relative to WT larvae (Fig. 8E,F). Furthermore, we examined the neuromuscular junction (NMJ) by performing immunohistochemistry for specific presynaptic (SV2) and postsynaptic (α-bungarotoxin, α-BTX) markers at 3 dpf (Fig. 8G). We observed a small, but significant, decrease in the number of pre-synaptic (SV2) puncta in *borcs7* F0 KO larvae relative to WT (Fig. 8G,H). However, this reduction did not translate into a significant decrease in the total number of NMJs, as determined by SV2 and α-BTX colocalization (Fig. 8I). Consistently, no significant difference was observed in the number of postsynaptic α-BTX-positive puncta between mutants and WT larvae (Fig. 8J).

**Figure 8.**
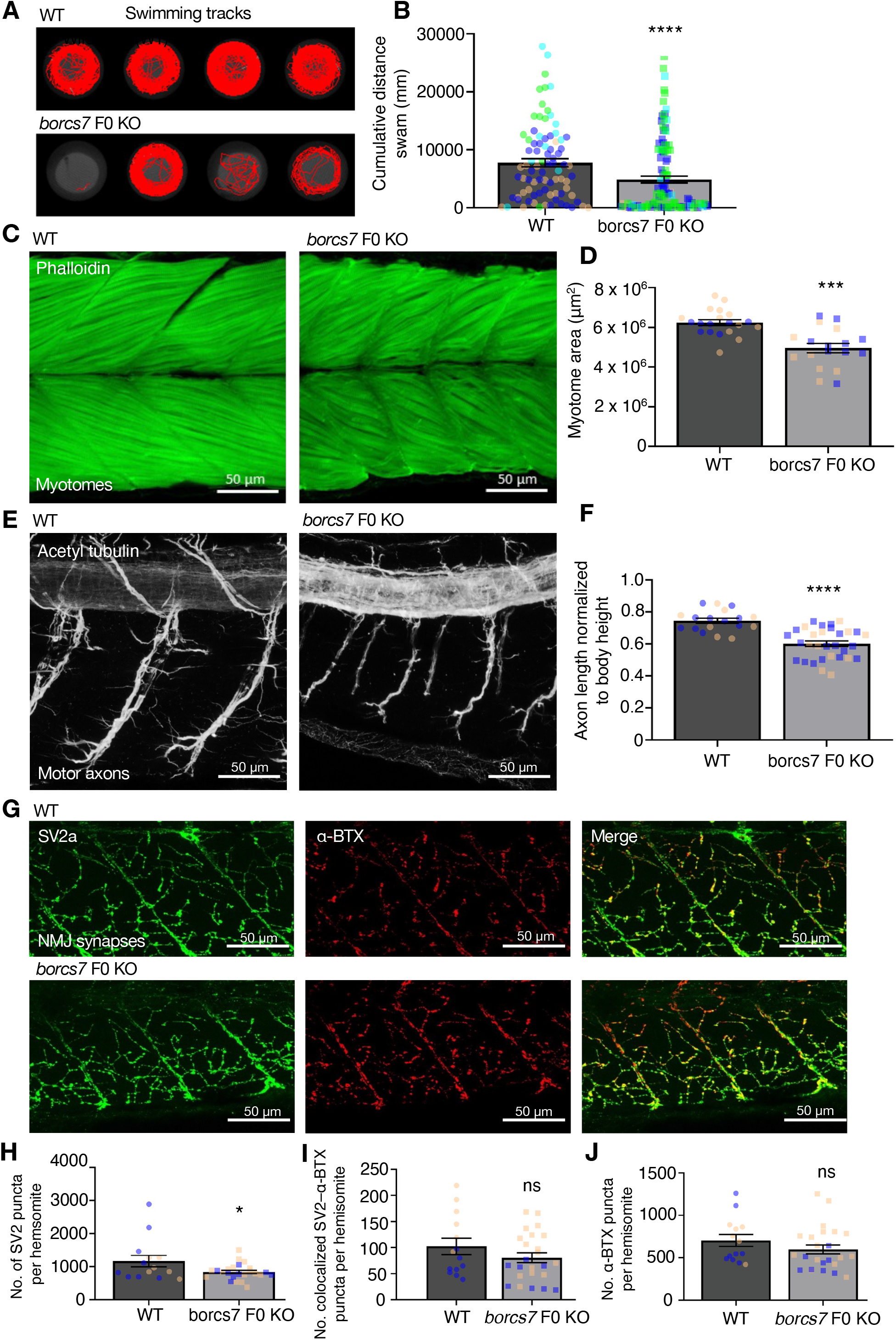
*borcs7* knockout impairs neuromuscular development and motility in zebrafish. **(A)** Representation of swimming tracks of four WT and four *borcs7* F0 KO 5-dpf zebrafish larvae in the light. **(B)** Quantification of cumulative swim distance of WT (*N* = 4, *n* = 48) and *borcs7* F0 KO (*N* = 4, *n* = 60) 5-dpf larvae from experiments like the one shown in panel A. **(C)** Phalloidin staining of muscle fibers at 3 dpf. Scale bar: 50 μm. **(D)** Quantification of myotome area in *borcs7* F0 KO (*N* = 2, *n* = 18) compared to WT (*N* = 2, *n* = 20) 3-dpf larvae from experiments like that shown in panel C. **(E)** Primary motoneuron visualization by acetyl tubulin staining. Scale bar: 50 μm. **(F)** Quantification of axon length in *borcs7* F0 KO (*N* = 2, *n* = 31) versus WT (*N* = 2, *n* = 18) 3-dpf larvae. **(G)** Neuromuscular junctions (NMJs) visualized by co-immunostaining with presynaptic (SV2; green) and postsynaptic (α-bungarotoxin; red) markers in 3 dpf larvae. Scale bar: 50 μm. **(H-J)** Quantitative analysis of presynaptic puncta (H), postsynaptic puncta (I), and co-localization of presynaptic and postsynaptic puncta in *borcs7* F0 KO (*n* = 24) compared to WT larvae (*n* = 14) at 3 dpf (*N* = 2). In all panels, bar graphs show the individual data points with a different color for each experiment, and the mean ± SEM of the means. Statistical significance was calculated by Mann-Whitney test or Student’s t-test. \**P*<0.05;\*\*\**P*< 0.001;\*\*\*\**P*<0.0001, ns = not significant. *N* denotes the number of independent experiments and *n* the number of measurements (replicates) per experiment.

These findings thus indicate that the zebrafish *borcs7* KO model exhibits neurological defects caused by impaired development of the central and peripheral nervous systems, consistent with the clinical presentation of the patients.

## Discussion

In this study, we establish BORCS7 as the fifth BORC subunit associated with a human Mendelian disorder, thus expanding the spectrum of BORC-associated neurodevelopmental disorders.^8,21,22,23,24,25,26^ We identified 11 affected individuals from 10 unrelated families carrying eight distinct homozygous *BORCS7* variants with phenotypes ranging from prenatal lethality to childhood-onset developmental encephalopathy. Neuroimaging studies revealed two recurrent phenotypes across the affected individuals: severe brain malformations and delayed myelination. Functional studies in a human heterologous cell system and fibroblasts from one affected individual showed that most variants reduce BORCS7 protein abundance, interfere with assembly into BORC, and/or disrupt lysosome positioning, autophagy, and cell spreading. Furthermore, zebrafish studies demonstrated loss of borcs7 caused abnormal lysosomal organization, increased neuronal apoptosis, impaired brain growth, and defective motor development. These findings identify BORCS7 deficiency as a disorder of lysosomal vesicle dynamics with prominent effects on nervous system development.

The clinical phenotype associated with BORCS7 deficiency closely resembles that associated with pathogenic variants in genes encoding other BORCS subunits, namely BORCS5,^22,24^ BORCS8,^21,25^ BLOC1S1,^23^ and SNAPIN.^26^ For all five disorders, postnatally affected individuals typically present with early-onset developmental delay, severe motor impairment, intellectual disability, feeding difficulties, epilepsy, and neuroimaging abnormalities that include delayed myelination or hypomyelination, thinning of the corpus callosum, and progressive cerebral atrophy. The phenotypic convergence, despite the different structural positions of the subunit variants within BORC, suggests that disease arises primarily from compromised integrity and function of the complex rather than from subunit-specific activities.

Our findings also contribute to the delineation of the clinical and developmental spectrum of BORC-associated disease by establishing a phenotypic continuum that ranges from prenatal lethality to survival into childhood with severe neurodevelopmental impairment. As reported for BORCS5^22,24^ BLOC1S1,^23^ and SNAPIN^26^ deficiencies, clinical severity of BORCS7 deficiency appears to reflect the amount of residual BORC activity. For instance, the complete loss-of-function variant p.Arg54Ter in FII:1 was associated with severe embryonic malformations, arthrogryposis, and stillbirth or neonatal death, whereas variants retaining partial activity were compatible with survival into late childhood with moderate-to-severe intellectual disability and delayed myelination. Congenital abnormalities including holoprosencephaly, schizencephaly, polymicrogyria, and complete commissural agenesis in some individuals (e.g., FII p.Arg54Ter, FIV:1 Ex3Δ, and FVI p.Gln10Ter) further indicate a requirement for BORC during early brain morphogenesis, in addition to its role in postnatal neuronal maintenance. Clinically, BORC-subunit deficiencies should therefore be considered both in fetuses with otherwise unexplained severe CNS malformations or prenatal lethality, and in children with neurodevelopmental impairment associated with delayed myelination.

Molecular analyses demonstrated that most of the tested variants impair BORCS7/BORC through several loss-of-function mechanisms. Truncating and splice-site variants reduced *BORCS7* transcript and BORCS7 protein abundance through NMD and/or proteasomal degradation, respectively, whereas the FI p.Val32Glu missense variant primarily interfered with BORC assembly without substantially affecting protein stability. Patient fibroblasts carrying the Ex3Δ variant showed near-complete loss of BORCS7 accompanied by reduced BORCS5 and BLOC1S1 abundance, consistent with destabilization of the complex. Secondary loss of BORC components has also been reported in BORCS5-, BORCS8-, and BLOC1S1-associated disease,^21,22,23^ suggesting that incorporation of individual subunits contributes to the stability of the complex. The effects of BORCS7 deficiency on other BORC components, together with impaired lysosome dispersal and autophagic, support an architectural role for BORCS7 in maintaining a functional complex.

The FV:1 p.Met1? (M1Δ) start-loss variant was a notable exception, behaving similarly to the WT allele in all cellular assays performed in this study. This may be explained by the adjacent methionine at position 2, which could permit alternative translation initiation and production of a nearly full-length protein. Consistent with this possibility, some bioinformatic tools predict the variant to be tolerated or benign, whereas others classify it as potentially deleterious (Supplementary Table 1). Because our assays rely on protein overexpression, subtle functional defects that manifest at endogenous expression levels may not have been detected. Partial preservation of BORCS7 function would also be compatible with the milder phenotype of FV:1, particularly with respect to motor and neurologic involvement, as well as brain development. Thus, while the clinical and experimental findings suggest residual BORCS7 function, the pathogenic contribution of the p.Met1? variant remains uncertain and warrants further investigation.

The zebrafish model provides complementary evidence that loss of Borcs7 interferes with nervous system development *in vivo*. Mutant animals showed reduced brain growth, impaired locomotion, abnormal motor axon development, and altered lysosomal organization. Increased neuronal apoptosis in the developing brain provides a potential cellular basis for the congenital microcephaly, cerebral atrophy, and severe brain malformations observed in some affected individuals. The combination of lysosomal abnormalities and neuronal loss indicates that appropriate BORC-dependent lysosomal organization is required during embryonic brain development as well as for later neuronal maintenance.

Motor abnormalities in Borcs7-deficient zebrafish further suggest involvement of both central and peripheral motor development. Reduced motor axon growth, diminished myotome size, and impaired locomotor activity were observed, whereas neuromuscular junction morphology was only mildly altered. This dissociation suggests that defective axonal development or maintenance, rather than a primary impairment of synapse formation, is a major contribution to the motor phenotype. Similar abnormalities reported in *borcs8-*, *borcs5-*, and *snapin*-KO zebrafish,^21,22,26^ point to a conserved requirement for BORC in neuronal survival and axonal growth.

The clinical and neuroimaging features of BORCS7 deficiency place it among the expanding group of developmental leukoencephalopathies caused by defects in intracellular membrane trafficking. Similar to disorders caused by pathogenic variants in other BORC subunits^21,22,23,24,25,26^ and components of the downstream HOPS complex,^41,42,43,44,45^ BORCS7 deficiency combines developmental brain abnormalities with progressive neurological dysfunction and, in a subset of affected individuals, delayed myelination. This overlap suggests that disturbances of lysosomal vesicle dynamics constitute an important pathogenic mechanism underlying developmental leukoencephalopathy, distinct from established mechanisms primarily affecting myelin proteins or oligodendrocyte development.

In conclusion, biallelic *BORCS7* variants cause a severe autosomal recessive developmental disorder with a spectrum extending from lethal congenital brain malformations to childhood-onset neurological disease. Genetic, biochemical, cellular, and zebrafish data connect BORCS7 deficiency to impaired BORC assembly, abnormal lysosomal vesicle organization, and disrupted nervous system development. Together with previous studies of BORCS5, BORCS8, BLOC1S1, and SNAPIN deficiency,^21,22,23,24,25,26^ our study defines a distinct group of neurodevelopmental diseases caused by disruption of BORC-dependent lysosomal vesicle dynamics.

## Data Availability

All data produced in the present study are available upon reasonable request to the authors

## Acknowledgements

We thank the patients and their parents for their participation in this study. Micropatterning of the coverslips was performed in the Microfabrication and Microfluidics Unit, NIBIB, NIH, with the assistance of Nicole Y. Morgan and Paniz Rezvan Sangsari. We thank Michael N. Sack’s laboratory for their gift of anti-BLOC1S1 antibody. This work utilized the computational resources of the NIH HPC Biowulf cluster (http://hpc.nih.gov).

## Author contributions

J.S.B., R.D.P., and R.M. conceived the study. R.M., M.Z., I.T., C.v.d.L., F.D.V., E.G.F., F.A.M., F.E., N.H., S.I., M.H., E.G.K., P.S., F.R., S.M., M.S.A.-H., M.Y.I., K.-E.H., S.L.S., K.T., A.K.A.-H., L.O., L.I., A.T., M.H.G., V.K., G.Z., P.B., A.B.-A., and H.H. performed variant identification and clinical genotyping. M.S. and A.S.A analyzed MRIs. R.D.P., A.E.G., and C.D.W. carried out the cellular experiments and structural predictions. A.P., A.S., and S.A.P. conducted the zebrafish studies. J.S.B., R.D.P., and S.A.P. wrote the manuscript with input from all the authors. All authors read, edited and approved the manuscript.

## Supplementary material

Supplementary Figures 1-4 Supplementary Materials and Methods

Supplementary Table 1. Characteristics of *BORCS7* variants

Supplementary Table 2. Cellular phenotypes of BORCS7 protein variants

Supplementary File. Raw western blotting

## Abbreviations

α-BTX: α-bungarotoxin
BLOC-1: biogenesis of lysosome-related organelles complex-1
BORC: BLOC-1-related complex
BORCS: BLOC-1-related complex subunit
cDNA: complementary DNA
dpf: days post-fertilization
Ex3Δ: exon 3-skipping transcript
gRNA: guide RNA
H & E: Hematoxylin and eosin
HOPS: homotypic fusion and vacuole protein sorting
IB: immunoblotting
IF: immunofluorescence microscopy
KO: knockout
LAMP1: lysosome-associated membrane protein 1
LC3B: microtubule-associated proteins 1A/1B light chain 3B
PFA: paraformaldehyde
NMD: nonsense-mediated mRNA decay
NMJ: neuromuscular junction
qRT-PCR: quantitative reverse transcription polymerase chain reaction
ROI: region of interest
WT: wild-type

## References

1. Ballabio A, Bonifacino JS. Lysosomes as dynamic regulators of cell and organismal homeostasis. Nat Rev Mol Cell Biol. 2020;21(2):101–118.

2. Jain A, Zoncu R. Lysosomes as hubs of metabolic sensing and cellular homeostasis. Mol Cell. 2026;86(3):533–552.

3. Platt FM, d’Azzo A, Davidson BL, Neufeld EF, Tifft CJ. Lysosomal storage diseases. Nat Rev Dis Primers. 2018;4(1):27.

4. Udayar V, Chen Y, Sidransky E, Jagasia R. Lysosomal dysfunction in neurodegeneration: Emerging concepts and methods. Trends Neurosci. 2022;45(3):184–199.

5. Pu J, Guardia CM, Keren-Kaplan T, Bonifacino JS. Mechanisms and functions of lysosome positioning. J Cell Sci. 2016;129(23):4329–4339.

6. Bonifacino JS, Neefjes J. Moving and positioning the endolysosomal system. Curr Opin Cell Biol. 2017;471–8.

7. Pu J, Schindler C, Jia R, Jarnik M, Backlund P, Bonifacino JS. BORC, a multisubunit complex that regulates lysosome positioning. Dev Cell. 2015;33(2):176–188.

8. De Pace R, Ghosh S, Williamson CD, Bonifacino JS. BLOC-1 and BORC: Complex regulators of endolysosomal dynamics. Cell Chem Biol. 2025;32(9):1106–1124.

9. Rosa-Ferreira C, Munro S. Arl8 and SKIP act together to link lysosomes to kinesin-1. Dev Cell. 2011;21(6):1171–1178.

10. Farías GG, Guardia CM, De Pace R, Britt DJ, Bonifacino JS. BORC/kinesin-1 ensemble drives polarized transport of lysosomes into the axon. Proc Natl Acad Sci U S A. 2017;114(14):E2955–E2964.

11. De Pace R, Britt DJ, Mercurio J, et al. Synaptic vesicle precursors and lysosomes are transported by different mechanisms in the axon of mammalian neurons. Cell Rep. 2020;31(11):107775.

12. Sasaki A, Nakae I, Nagasawa M, et al. Arl8/ARL-8 functions in apoptotic cell removal by mediating phagolysosome formation in Caenorhabditis elegans. Mol Biol Cell. 2013;24(10):1584–1592.

13. Khatter D, Raina VB, Dwivedi D, Sindhwani A, Bahl S, Sharma M. The small GTPase Arl8b regulates assembly of the mammalian HOPS complex on lysosomes. J Cell Sci. 2015;128(9):1746–1761.

14. Jia R, Guardia CM, Pu J, Chen Y, Bonifacino JS. BORC coordinates encounter and fusion of lysosomes with autophagosomes. Autophagy. 2017;13(10):1648–1663.

15. Boda A, Lőrincz P, Takáts S, et al. Drosophila Arl8 is a general positive regulator of lysosomal fusion events. Biochim Biophys Acta Mol Cell Res. 2019;1866(4):533–544.

16. Anderson J, Walker G, Pu J. BORC-ARL8-HOPS ensemble is required for lysosomal cholesterol egress through NPC2. Mol Biol Cell. 2022;33(9):ar81.

17. Schleinitz A, Pöttgen LA, Keren-Kaplan T, et al. Consecutive functions of small GTPases guide HOPS-mediated tethering of late endosomes and lysosomes. Cell Rep. 2023;42(1):111969.

18. Shelke GV, Williamson CD, Jarnik M, Bonifacino JS. Inhibition of endolysosome fusion increases exosome secretion. J Cell Biol. 2023;222(6):e202209084.

19. Snouwaert JN, Church RJ, Jania L, et al. A mutation in the Borcs7 subunit of the lysosome regulatory BORC complex results in motor deficits and dystrophic axonopathy in mice. Cell Rep. 2018;24(5):1254–1265.

20. De Pace R, Ghosh S, Ryan VH, et al. Messenger RNA transport on lysosomal vesicles maintains axonal mitochondrial homeostasis and prevents axonal degeneration. Nat Neurosci. 2024;27(6):1087–1102.

21. De Pace R, Maroofian R, Paimboeuf A, et al. Biallelic BORCS8 variants cause an infantile-onset neurodegenerative disorder with altered lysosome dynamics. Brain. 2024;147(5):1751–1767.

22. Mencacci NE, Minakaki G, Maroofian R, et al. Pathogenic variants in BORCS5 cause a spectrum of neurodevelopmental and neurodegenerative disorders with lysosomal dysfunction. J Clin Invest. 2026;136(11):e195336.

23. De Pace R, Dominguez Gonzalez CA, Williamson CD, et al. BLOC1S1 variants cause lysosomal and autophagic defects resulting in a hypomyelinating leukodystrophy with epileptic encephalopathy. Am J Hum Genet. 2026;113(4):736–753.

24. Fisher Y, Greenberg O, Shannon P, et al. Neuroaxonal dystrophy with osteopetrosis associated with a novel biallelic nonsense homozygous variant in BORCS5. Am J Med Genet A. 2025;197(11):e64164.

25. Abdel-Hamid MS, ElKhayat SH, Abdel-Salam GMH. A further case supporting BORCS8 as a cause of an infantile-onset neurodegenerative disorder. Clin Genet. 2026;109(2):396–397.

26. Yousaf H, de Koning MA, Khan K, et al. Bi-allelic deleterious variants in SNAPIN, which encodes a retrograde dynein adaptor, cause a prenatal-onset neurodevelopmental disorder. Am J Hum Genet. 2025;112(10):2402–2421.

27. Bertoli-Avella AM, Kandaswamy KK, Khan S, et al. Combining exome/genome sequencing with data repository analysis reveals novel gene-disease associations for a wide range of genetic disorders. Genet Med. 2021;23(8):1551–1568.

28. Cohen ASA, Farrow EG, Abdelmoity AT, et al. Genomic answers for children: Dynamic analyses of >1000 pediatric rare disease genomes. Genet Med. 2022;24(6):1336–1348.

29. Dafsari HS, Pemberton JG, Ferrer EA, et al. PI4K2A deficiency causes innate error in intracellular trafficking with developmental and epileptic-dyskinetic encephalopathy. Ann Clin Transl Neurol. 2022;9(9):1345–1358.

30. Papadopoulos JS, Agarwala R. COBALT: Constraint-based alignment tool for multiple protein sequences. Bioinformatics. 2007;23(9):1073–1079.

31. Verkerk AJ, Schot R, Dumee B, et al. Mutation in the AP4M1 gene provides a model for neuroaxonal injury in cerebral palsy. Am J Hum Genet. 2009;85(1):40–52.

32. Ghosh S, Singh J, Damseh NS, et al. EIPR1 variants cause a neurodevelopmental disorder with endolysosomal and dense core vesicle defects. Brain. 2025;149(5):1568–1585.

33. Westerfield M. The zebrafish book: A guide for the laboratory use of zebrafish http://zfin.org/zf_info/zfbook/zfbk.html. 2000

34. Kimmel CB, Ballard WW, Kimmel SR, Ullmann B, Schilling TF. Stages of embryonic development of the zebrafish. Dev Dyn. 1995;203(3):253–310.

35. Maher S, Langlois Bernard E, Zaouter C, Patten SA. MED27 function is essential for cerebellar development and motor behaviour. Brain. 2025;148(11):e100–e103.

36. Singh J, Pan YE, Patten SA. NMJ analyser: A novel method to quantify neuromuscular junction morphology in zebrafish. Bioinformatics. 2023;39(12):btad720.

37. Williamson CD, Guardia CM, De Pace R, Bonifacino JS, Saric A. Measurement of lysosome positioning by shell analysis and line scan. Methods Mol Biol. 2022;2473285–306.

38. Ge X, Ren J, Gu K, Gong W, Shen K, Feng W. The structure and assembly of the hetero-octameric BLOC-one-related complex. Structure. 2025;33(2):234–246.e6.

39. More KJ, Kaufman JGG, Dacks JB, Manna PT. Evolutionary origins of the lysosome-related organelle sorting machinery reveal ancient homology in post-endosome trafficking pathways. Proc Natl Acad Sci U S A. 2024;121(43):e2403601121.

40. Guardia CM, Farías GG, Jia R, Pu J, Bonifacino JS. BORC functions upstream of kinesins 1 and 3 to coordinate regional movement of lysosomes along different microtubule tracks. Cell Rep. 2016;17(8):1950–1961.

41. Edvardson S, Gerhard F, Jalas C, et al. Hypomyelination and developmental delay associated with VPS11 mutation in ashkenazi-jewish patients. J Med Genet. 2015;52(11):749–753.

42. Zhang J, Lachance V, Schaffner A, et al. A founder mutation in VPS11 causes an autosomal recessive leukoencephalopathy linked to autophagic defects. PLoS Genet. 2016;12(4):e1005848.

43. Steel D, Zech M, Zhao C, et al. Loss-of-function variants in HOPS complex genes VPS16 and VPS41 cause early onset dystonia associated with lysosomal abnormalities. Ann Neurol. 2020;88(5):867–877.

44. Sanderson LE, Lanko K, Alsagob M, et al. Bi-allelic variants in HOPS complex subunit VPS41 cause cerebellar ataxia and abnormal membrane trafficking. Brain. 2021;144(3):769–780.

45. van der Welle REN, Jobling R, Burns C, et al. Neurodegenerative VPS41 variants inhibit HOPS function and mTORC1-dependent TFEB/TFE3 regulation. EMBO Mol Med. 2021;13(5):e13258.

46. Lord SJ, Velle KB, Mullins RD, Fritz-Laylin LK. Superplots: Communicating reproducibility and variability in cell biology. J Cell Biol. 2020;219(6):e202001064.

