## Supplementary for "Biallelic *BORCS7* variants define a novel BORC-associated neurological disorder linked to impaired lysosome dynamics"

### Supplementary materials and methods

#### Skin fibroblast micropatterning and morphometric analysis

Coverslips were initially treated with low-pressure oxygen plasma for 1 min, then individually coated with 50 μL of 0.1 mg/mL poly-L-lysine-graft-polyethylene glycol (PLL-g-PEG; SuSoS) in 10 mM HEPES (pH 7.4) for 1 h at room temperature. Following incubation, coverslips were dried and stored at room temperature; while stable for several days, optimal plating efficiency was achieved when used within 24 h. A quartz-chrome photomask (Front Range Photomask, Las Vegas NV) containing the circular micropatterns was cleaned with 70% ethanol to eliminate organic residues and exposed to deep ultraviolet (UV) light for 5 min to render the surface hydrophilic. The PEGylated face of each coverslip was then placed in contact with the chrome-coated side of the photomask, separated by a 5-μL droplet of water. This assembly was exposed to deep UV light for 12 min at approximately 0.5 inches from the lamp. Coverslips were separated from the photomask using plastic tweezers with the aid of water. The patterned coverslips were then individually covered with 50 ul of a mixture of rhodamine fibronectin (FNR01-A; Cytoskeleton) in PBS, at room temperature for 1 h, at a concentration of 40 μg/ml. Coverslips were placed in a 12 wells plate and 100’000 fibroblasts were plated onto each coverslip. After 4 h cells were fixed using 4% PFA for 15 min and stained for actin.

### Supplementary Figures 1-4

### Supplementary Tables

**Supplementary Table 1. Characteristics of *BORCS7* variants**

**Supplementary Table 2. Cellular phenotypes of BORCS7 protein variants**

### Supplementary Raw Western Blotting

### Supplementary Figure 1

**A**

```
                                                                                              M1I      G10*
H. sapiens      NP_001129672.1  1    ---------------------------------------------------------MMATGTPESQARFGQSVKGLLTE  23
M. musculus     NP_079839.1     1    ----------------------------------------------------------MATGTPDSQARFGQSVKGLLTE  22
D. rerio        NP_001035077.1  1    ----------------------------------------------------------MASS--ETQPRFGQSVKGLLSD  20
X. tropicalis   NP_001016829.1  1    --------------------------------------------------MEKEAGSKM-TASTEGQARYGQSVKGLLTE  29
G. gallus       XP_015144125.1  1    ---------------------------------------------------------MAAGGAAEAQARFGHSVKGLLTE  23
B. taurus       XP_002698544.3  1    msinrrgtqdanaeesavmqltgrigtekktppflplctsfgpgdspspvGRRSVAEVMATGTPDSQARFGQSVKGLLTE  80
P. troglodites  XP_009457419.1  1    --meee------------------------tplflplclsfgpgdspssvRNRSLTEMMATGTPESQARFGQSVKGLLTE  54
S. scrofa       XP_013845935.1  1    mrpslt------------------------tspclplcasfgpsdlpspvRRCSLFEVMATGTPDSQARFGQSVKGLLTE  56

                                            V32E   V39E  L48_D68Δ R54*                                        S69ARSYSEEC*
H. sapiens      NP_001129672.1  24   KVTTCGTDVIALTKQVLKGSRSSELLGQAARNMVLQEDAILHSED-----------------------------SLRKMA  74
M. musculus     NP_079839.1     23   KVNTCGTDVIALTKQVLKGSRSSELLGQAARNMVLQEDAILHSED-----------------------------SLRKMA  73
D. rerio        NP_001035077.1  21   KVTSCSGDVIALTRQVLKGSRSQELLSQAARNMVIQEDAILHSED-----------------------------SLRKMS  71
X. tropicalis   NP_001016829.1  30   KVSTCGADVIALTKQVLKGSHSSELLGQAARNMVMQEDSILHSED-----------------------------SLRKMA  80
G. gallus       XP_015144125.1  24   KVTSCGTDVIALTKQVLKGSRSAELLGQAARNMVMQEDAILHSEDvscvcllgqprfcwaaavggihsrscspqSLRKMA  103
B. taurus       XP_002698544.3  81   KVNTCGTDVIALTKQVLKGSRSSELLGQAARNMVLQEDAILHSED-----------------------------SLRKMA  131
P. troglodites  XP_009457419.1  55   KVTTCGTDVIALTKQVLKGSRSSELLGQAARNMVLQEDAILHSED-----------------------------SLRKMA  105
S. scrofa       XP_013845935.1  57   KVNTCGTDVIALTKQVLKGSRSSELLGQAARNMVLQEDAILHSED-----------------------------SLRKMA  107
                                                         L48VSWKWTLPA*

                                                  N90K*
H. sapiens      NP_001129672.1  75   IITTHLQYQQEAIQKNVEQSSDLQDQLNHLLK  106
M. musculus     NP_079839.1     74   IITTHLQYQQEAIQKNVEQSPDLQDQLSHLLK  105
D. rerio        NP_001035077.1  72   IITTHLQYQQEAIQKNVEHSKNLQDQLRHLMK  103
X. tropicalis   NP_001016829.1  81   IITTHLQYQQEAIQKNVEQSSNLQDQLKHLLK  112
G. gallus       XP_015144125.1  104  IITTHLQYQQEAIQKNVEQSSNLRDQLSHLLK  135
B. taurus       XP_002698544.3  132  IITTHLQYQQEAIQKNVEQSSNLQDQLNHLLK  163
P. troglodites  XP_009457419.1  106  IITTHLQYQQEAIQKNVEQSSDLQDQLNHLLK  137
S. scrofa       XP_013845935.1  108  IITTHLQYQQEAIQKNVEQSSNLQDQLNHLLK  139
```

**B**

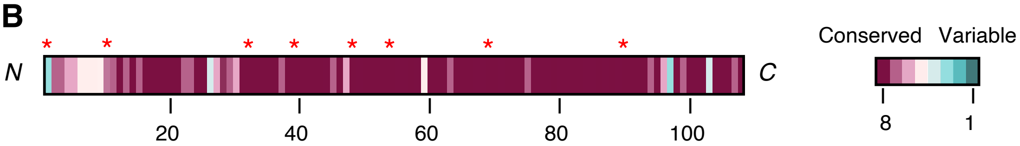


**C**

```
WT                    MMATGTPESQARFGQSVKGLLTEKVTTCGTDVIALTKQVLKGSRSSELLGQAA 53
p.Gln10Ter            MMATGTPESQ*
p.Val32Glu            MMATGTPESQARFGQSVKGLLTEKVTTCGTDEIALTKQELKGSRSSELLGQAA
p.Val39Glu            MMATGTPESQARFGQSVKGLLTEKVTTCGTDVIALTKQELKGSRSSELLGQAA
p.Arg54Ter            MMATGTPESQARFGQSVKGLLTEKVTTCGTDVIALTKQVLKGSRSSELLGQAA
p.Ser69AlafsTer9      MMATGTPESQARFGQSVKGLLTEKVTTCGTDVIALTKQVLKGSRSSELLGQAA
p.Asn90LysfsTer2      MMATGTPESQARFGQSVKGLLTEKVTTCGTDVIALTKQVLKGSRSSELLGQAA
p.Met1?               -MATGTPESQARFGQSVKGLLTEKVTTCGTDVIALTKQVLKGSRSSELLGQAA
p.Leu48_Asp68del      MMATGTPESQARFGQSVKGLLTEKVTTCGTDVIALTKQVLKGSRSSE------
p.Leu48ValfsTer10     MMATGTPESQARFGQSVKGLLTEKVTTCGTDVIALTKQVLKGSRSSEVSWKWT

WT                    RNMVLQEDAILHSEDSLRKMAIITTHLQYQQEAIQKNVEQSSDLQDQLNHLLK 106
p.Gln10Ter
p.Val32Glu            RNMVLQEDAILHSEDSLRKMAIITTHLQYQQEAIQKNVEQSSDLQDQLNHLLK
p.Val39Glu            RNMVLQEDAILHSEDSLRKMAIITTHLQYQQEAIQKNVEQSSDLQDQLNHLLK
p.Arg54Ter            R*
p.Ser69AlafsTer9      RNMVLQEDAILHSEDSARSYSEEC*
p.Asn90LysfsTer2      RNMVLQEDAILHSEDSLRKMAIITTHLQYQQEAIQKNK*
p.Met1?               RNMVLQEDAILHSEDSLRKMAIITTHLQYQQEAIQKNVEQSSDLQDQLNHLLK
p.Leu48_Asp68del      ----------------LRKMAIITTHLQYQQEAIQKNVEQSSDLQDQLNHLLK
p.Leu48ValfsTer10     LPA*
```

**Supplementary Figure 1. BORCS7 amino acid sequence conservation across vertebrates and predicted sequence of the variants. (A)** Amino acid sequence alignment of BORCS7 from different vertebrate species and position of the variants. Blue = mismatched amino acids; red = identical amino acids; gray = amino acids lacking a match in all orthologs. **(B)** Amino acid conservation of BORCS7 from the species in panel A aligned to human BORCS7. Conservation was calculated as a percent residue match between species with the human sequence, as described in the Materials and methods section, and represented graphically with a teal (low conservation between species) to maroon (high conservation between species) scale. **(C)** Amino acid sequence of the BORCS7 WT and variants described in this study. Predicted splice products are shown in parenthesis; p.(Ser69AlafsTer9) (Ex3Δ) was experimentally validated.

### Supplementary Figure 2

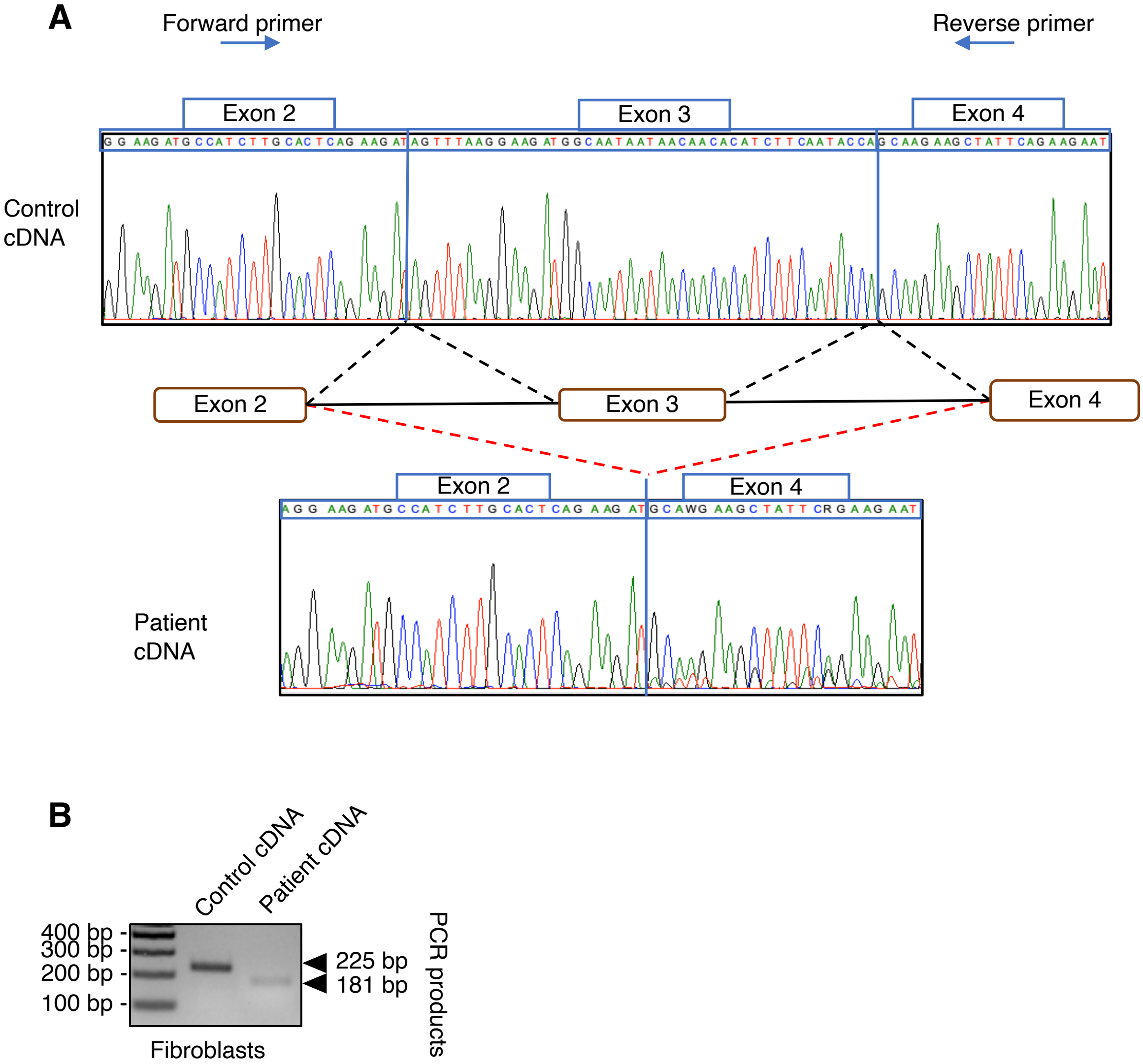


**Supplementary Figure 2. Control and patient FIV:1 cDNA sequencing analysis. (A)** The FIV unaffected parent and the affected FIV:1 child cDNAs were extracted from fibroblast primary cultures and analyzed by Sanger sequencing. The exons and DNA base pairs are indicated. **(B)** Agarose gel electrophoresis and GelRed® staining of cDNA *BORCS7* PCR products yields a 225-bp fragment for the parent (Control cDNA) and 181-bp fragment for the affected child (Patient cDNA). The PCR amplification was performed using primers for Exons 2 and 4 of *BORCS7* mRNA.

### Supplementary Figure 3

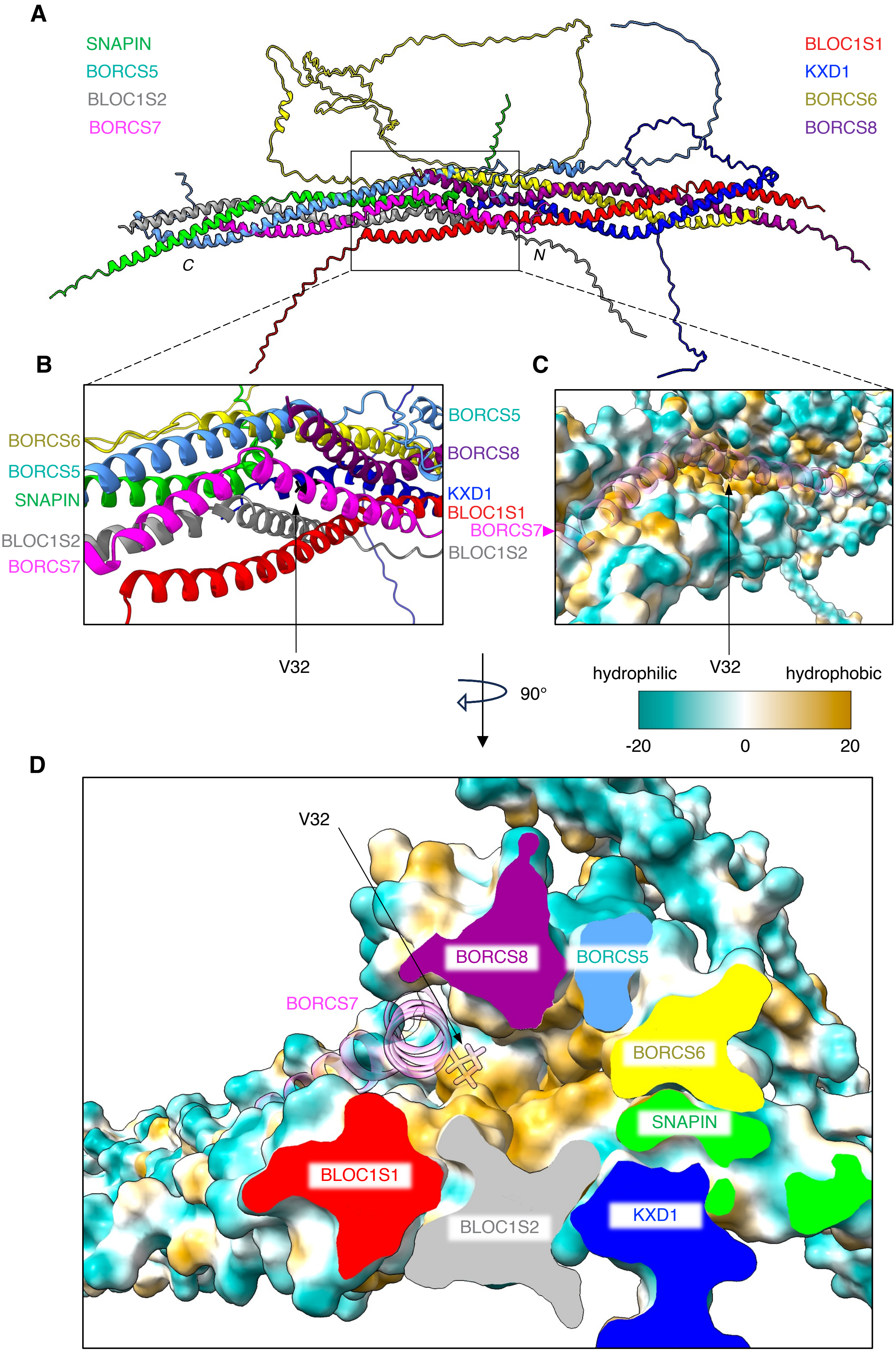

**Supplementary Figure 3. Structural predictions of the effect of the V32E variant.**
**(A)** Ribbon structure of the BORC complex predicted by AlphaFold Multimer. BORC subunits are shown in different colors, and *N*- and *C*-termini of BORCS7 are indicated. **(B)** Close-up view shows the position of BORCS7 V32 within the head-to-head interface of the BORC hemicomplexes, with ribbon structures colored by individual subunits as in panel A. **(C)** Same close-up view as in panel B with surface structures of all subunits except BORCS7 shown, colored by molecular hydrophilicity potential (dark cyan represents high hydrophilic potential, white is neutral, and dark goldenrod represents high hydrophobic potential). A slightly transparent BORCS7 ribbon structure is colored as in panels A and B with the position of V32 shown. **(D)** Alternate view of panel C, made by rotating the model 90 degrees about the z-axis and making a cross-sectional cut, displaying the hydrophobic environment surrounding BORCS7 V32. BORC subunits are identified along the cross-sectional cut, where they are colored as in panels A and B.

### Supplementary Figure 4

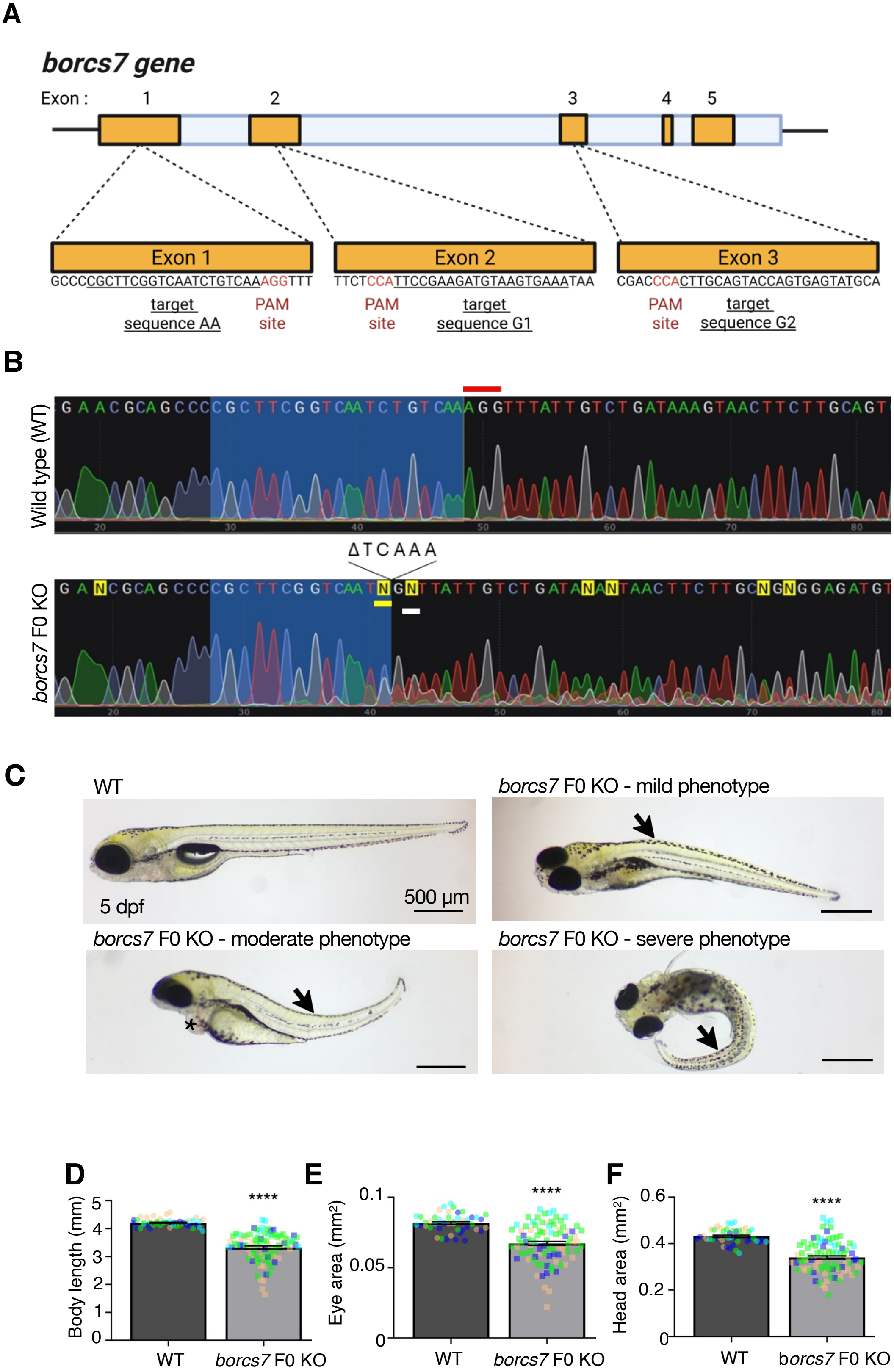

**Supplementary Figure 4. Construction of *borcs7* F0 KO zebrafish and morphological phenotypes at 5 dpf.** **(A)** Schematic representation of the three crRNA target sites on exon 1, exon 2 and exon 3 of zebrafish *borcs7* model. **(B)** Sequencing showing induced mutations in *borcs7* F0 KO zebrafish. Red line: PAM site. White line: inconclusive guanine. **(C)** Morphology of *borcs7* F0 KO compared to WT zebrafish at 5-day dpf. Arrows show curvature. Asterisk shows edema. Scale bar: 500 μm. **(D-F)** Quantification of body length (D), eye size (E) and head size (F) of WT ($n = 23$) and *borcs7* F0 KO ($n = 51$) larvae at 5 dpf ($N = 4$). Data are represented as the individual data points with a different color for each experiment, and the mean ± SEM of the means. Statistical significance was calculated by Mann-Whitney test. $****P<0.0001$. $N$ denotes the number of independent experiments and $n$ the number of measurements (replicates) per experiment.

**Supplementary Table 1. Characteristics of *BORCS7* variants**

| Family:individual | FI:1 | FII:1; FII:2 | FIII:1; FVII:1; FVIII:1 | FIV:1 | FV:1 | FVI:1 | FIX:1 | FX:1 (allele 1) | FX:1 (allele 2) |
| --- | --- | --- | --- | --- | --- | --- | --- | --- | --- |
| **General information** | | | | | | | | | |
| Genomic position change | GrGRCh38, chr10:102854381T>A | GrGRCh38, chr10:102860350C>T | GrGRCh38, chr10:102862871A>G | GrGRCh38, chr10:102860543T>C | GrGRCh38, chr10:102854289G>C | GrGRCh38, chr10:102854314C>T | GrGRCh38, chr10: 102854402 T>A | GrGRCh38, chr10: 102860303-102862958 deletion | GrGRCh38, chr10: 102860396T>A |
| Coding sequence change | *BORCS7* (NM_144591.4): c.95T>A | BORCS7 (NM_144591.4): c.160C>T | *BORCS7* (NM_144591.4): c.270-2A>G | *BORCS7* (NM_144591.4): c.248+2T>C | *BORCS7* (NM_144591.4): c.3G>C | *BORCS7* (NM_144591.4): c.28C>T | *BORCS7* (NM_144591.4): c.116T>A | *BORCS7* (NM_144591.4): c.142-29_321+34del | *BORCS7* (NM_144591.4): c.204+2T>A |
| Protein sequence change | p.Val32Glu | p.Arg54Ter | p.Asn90LysfsTer2 (predicted) | p.Ser69AlafsTer9 | p.Met1? | p.Gln10Ter | p.Val39Glu | p.Leu48ValfsTer10 (predicted) | p.Leu48_Asp68del (predicted) |
| Consequence | Missense variant | Nonsense variant | Canonical splice-acceptor variant | Canonical splice-donor variant, Exon 3 skipping | Initiator codon variant | Nonsense variant | Missense variant | Exon 2 to 5 deledion | Canonical splice-donor variant, Exon 2 skipping |
| **Frequency** | | | | | | | | | |
| dbSNP rsID | rs749889707 | rs762780871 | NA | NA | NA | rs1309910292 | NA | NA | rs374167488 |
| gnomAD v4.1.0 (Highest subpopulation if applicable) (807,162 genomes) | 0.000037 | 0.000003099 | 0.000001249 | 0 | 0.000001245 | 6.23E-07 | NA | NA | 0.0000164 |
| KAVIAR (~13,200 genomes and ~64,600 exomes) | 0.0013% | 0.0013% | 0 | 0 | 0 | 0 | NA | NA | 0.0013% |
| **Pathogenicity predictions** | | | | | | | | | |
| GERP RS | 5.73, Likely deleterious | 5.03, Likely deleterious | 6.07, Likely deleterious | 5.83, Likely deleterious | 3.07, Moderately deleterious | 5.92, Likely deleterious | 5.92, Likely deleterious | NA | 4.8, Likely deleterious |
| CADD_Phred | 32, Likely deleterious and pathogenic | 37, Likely deleterious and pathogenic | 34, Likely deleterious and pathogenic | 33, Likely deleterious and pathogenic | 12.5, Potetntially deleterious (worth of attention with other evidence) | 38, Likely deleterious and pathogenic | 31, Likely deleterious and pathogenic | NA | 34, Likely deleterious and pathogenic |
| SIFT | 0.005, Damaging | NA | NA | NA | 0.276, Tolerated/benign | NA | 0.001, Damaging | NA | NA |
| MutationTaster | 0.999994, Disease causing | 1, Disease causing | 1, Disease causing | 1, Disease causing | 0.999997, Disease causing | 1, Disease causing | 0.999999, Disease causing | NA | 1, Disease causing |
| PhyloP | 6.36, Moderate conserved nucleotide | 4.93, Moderate conserved nucleotide | 3.67, Moderate conserved nucleotide | NA | 1.45, Moderate conserved nucleotide | 8.9, highly conserved nucleotide | NA | Na | 6.33, Moderate conserved nucleotide |
| AlphaMissense | 0.98, Likely | NA | NA | NA | NA | NA | 0.99, Likely | NA | NA |
| MetaRNN | 0.7819, Pathogenic | NA | NA | NA | 0.2017, Benign | NA | 0.853, Pathogenic | NA | NA |

NA = not available: scores are not available for this variant or the variant is not present in the database
(predicted) = prediction based on on genomic position or https://spliceailookup.broadinstitute.org/

**Supplementary Table 2. Cellular phenotypes of functionally characterized BORCS7 protein variants**

| Subjects | FI | FII | FIII; FVII; FVIII | FIV | FV |
| --- | --- | --- | --- | --- | --- |
| Amino-acid change | p.Val32Glu | p.Arg54Ter | p.Asn90LysfsTer2 | Exon 3 deletion | p.Met1? |
| Abbreviation | V32E | R54* | N90K* | Ex3Δ | M1Δ |
| Expression | Normal | Absent | Reduced | Reduced | Normal |
| Complex assembly | Reduced | Reduced | Reduced | Reduced | Normal |
| Rescue of lysosome dispersal | Reduced | Reduced | Reduced | Reduced | Normal |
| Rescue of low LC3B levels | Reduced | Reduced | Normal | Reduced | Normal |

### Figure 2A

HA

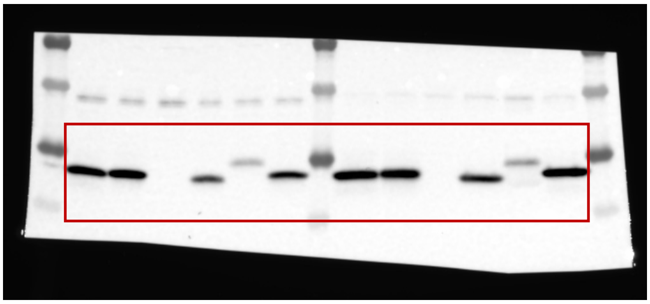

BORCS5

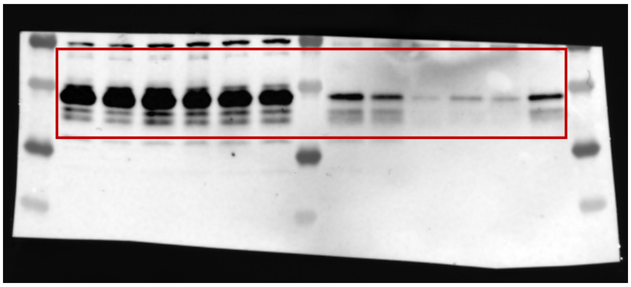

BLOC1S1

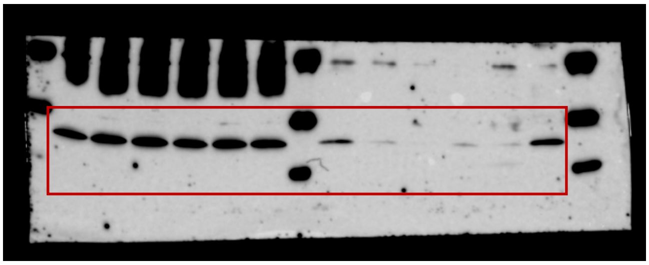

SNAPIN

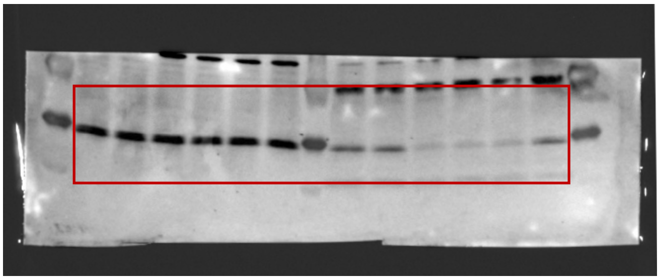

α-tubulin

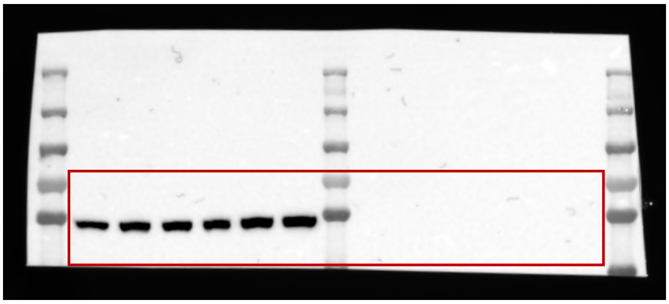

### Figure 2C

HA

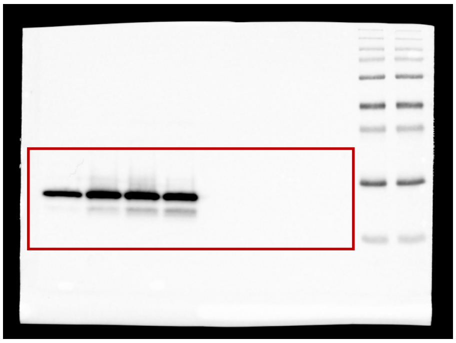

α-tubulin

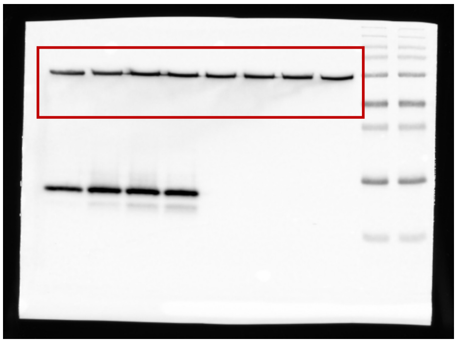

HA

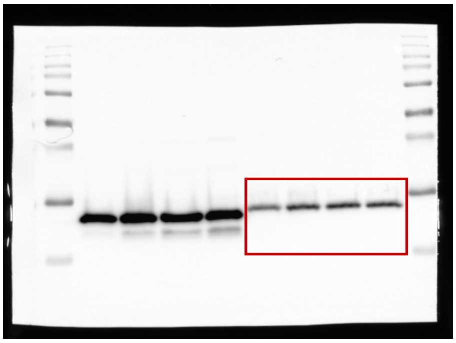

α-tubulin

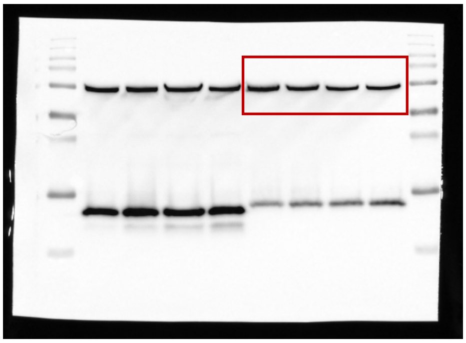

HA

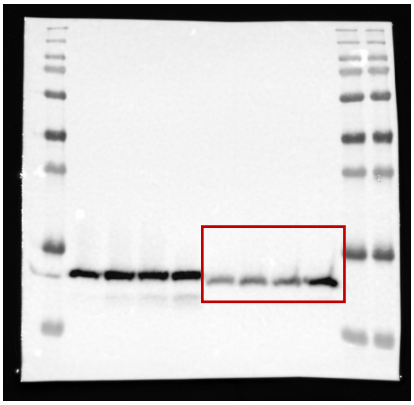

α-tubulin

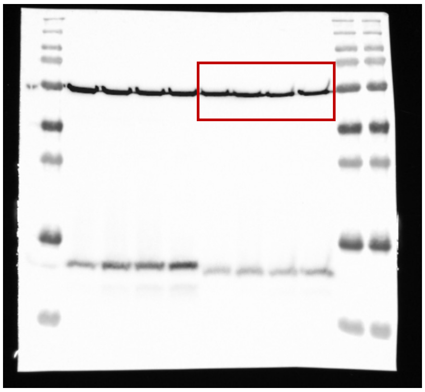

### Figure 5A

BORCS

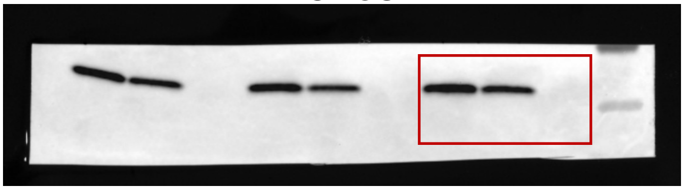

BORCS

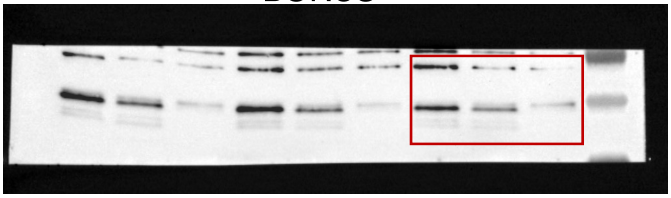

α-tubulin

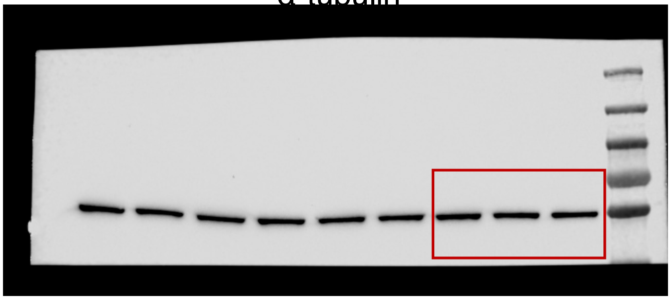

BLOC1

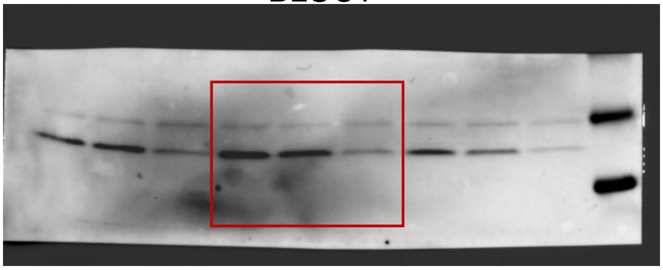

BLOC1S5

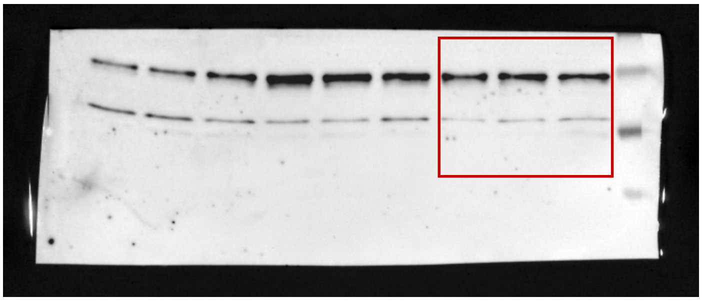

GAPDH

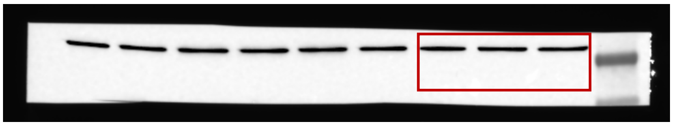
